# Consumer perspectives and behaviours towards restrictions on volume-type price promotions on less healthy foods in England’s supermarkets: Inductive thematic analysis of one-to-one interviews

**DOI:** 10.64898/2026.12.16.26370667

**Authors:** Natalie Egan, Martin White, Oliver T. Mytton, Christina Vogel, Richard Smith, John Rahilly, Berill Takacs, Mario Cortina-Borja, Paul Dobson, Antonieta Medina-Lara, Jean Adams

## Abstract

In October 2025 England became the first country to restrict volume-type price promotions (such as “buy one, get one free”) on foods high in fat, salt or sugar (HFSS), with two large supermarket chains already voluntarily doing so. No research has examined consumer impacts of these novel measures to make food retail environments healthier. We conducted semi-structured interviews (January-July 2026) with 31 supermarket shoppers in England, purposively sampled for diversity in age, gender, region and socioeconomic status, to explore perspectives and behaviours towards the restrictions. Transcripts were analysed inductively. Five themes explored consumer relationships to volume-type HFSS price promotions, or supporting context: Shopping During a Cost-Of-Living Crisis; The Loss of a Valuable Tool; Promotions as a Challenging Force to Resist; Restrictions as a Drop in the Ocean of Food Retail Problems; and The Restrictions Igniting Political and Philosophical Views. Shoppers experienced price promotions differently depending on life circumstances, and all felt strain from the cost-of-living crisis. Supporters of restrictions included people with impulse-control difficulties and health concerns, who found promotions hard to resist. Opponents, often caregivers, valued promotions for stockpiling long-lasting foods used for hosting, gifting or packing lunchboxes, or were driven by political-philosophical views. Participants saw the restrictions as negligible given the growing prevalence of loyalty card discounts and were sceptical of supermarkets’ motives for implementing voluntary promotions restrictions. Policymakers should mitigate the potential burdens of restrictions on caregivers, consider extending regulation to loyalty card promotions, and prioritise access to affordable healthy food amid the cost-of-living crisis.

## Background

With future environmental and population health at stake, transitioning food systems is a global public policy priority (1). Supermarkets are a priority for this transition (2); in the United Kingdom (UK), around 75% of food consumed is purchased in supermarkets or in convenience stores (3). These grocery environments offer wide availability and heavy promotion of foods that are energy-dense, nutrient-poor, and highly processed (4).

Consumption of such foods is linked to elevated rates of diet-related chronic disease (5,6). Recognising the health impacts associated with these foods, countries including the United Kingdom, Mexico, Chile, Australia and New Zealand have begun regulating grocery food retail environments as a public health policy strategy (7–12).

In England’s retail stores, volume-type price promotions (such as “buy one, get one free”, “multibuy” or “50% extra free”) strongly influence shoppers’ food purchases (13). Retailers frequently use these types of promotions in-store to market less healthy food products (14), often working against consumers’ own efforts to eat more healthily (15). Historically, most supermarkets chains in England have relied on volume-type price promotions as a promotional strategy. Among the eight supermarkets with the highest market share in England (together accounting for 92% of all supermarket sales) (16), six have made regular use of volume-type price promotions, while the two largest discount chains have instead competed on consistently lower standard prices (17).

As part of a broader public health policy agenda aimed at reshaping retail environments, on 1 October 2025 the UK Government implemented the “Promotions” component of the “Food (Promotions and Placement)” regulations in England (hereafter referred to as *the promotions regulations*). The promotions regulations limit volume-type price promotions of products classified as high in fat, salt or sugar (HFSS) using the UK Nutrient Profiling Model within 13 food and drink product categories in retail stores that employ 50 or more employees (18,19). The earlier “Placement” component of the same regulations, introduced in October 2022, restricted prominent in-store positioning of HFSS products in the same 13 categories at checkouts, aisle-ends and store entrances (20). England was the first country in the world to introduce restrictions on promotions (19), with Wales and Scotland following respectively on 26 March 2026 and 1^st^ October 2026 (16). As such, England is in the vanguard as the world’s first test case of regulating promotions as a public health policy measure.

The implementation of promotions regulations has overlapped with an ongoing cost-of-living crisis in the United Kingdom (21). Between November 2020 and November 2025, food and non-alcoholic drink prices rose by 38.6% (22), and as of September 2024, the number of people reporting experiencing food insecurity was 5.4 million (23). Food insecurity has been associated with increased use of supermarket offers among adults in England and Scotland (24).

Interacting with this context, the road towards implementation of the promotions regulations was rocky. The policy idea first surfaced in a leaked obesity strategy document under the Cameron Government in 2015 (25), although it was not included in the formal plan announced in 2016 (26). It was included in the form of multi-buy and “unlimited refill” restrictions in the 2018 childhood obesity plan, with a formal consultation under the May Government in 2019 (27). It was again included in the Conservative government’s obesity strategy under Prime Minister Johnson in 2020 (28), enacted into law in December 2021, and initially scheduled to take effect in April 2022 (20). Implementation was then pushed back by the Johnson and Sunak Conservative governments (29), who each publicly justified these pushbacks over fears the policy would drive up food prices amid the ongoing cost-of-living crisis (18). The regulations finally took effect under Starmer’s Labour government in October 2025 (18), although the government had separately indicated the policy could eventually be repealed in favour of “smarter regulation”, which will mandate supermarkets to report and then meet thresholds for “healthy” sales via methods of their own choosing (30,31).

Against this backdrop, and at different timepoints ahead of the government promotions regulations coming into force, two supermarket chains moved independently to voluntarily restrict certain HFSS volume-type price promotions. One chain withdrew “multibuy” deals, such as 2-for-1 offers, across its entire food range in 2016, while the other eliminated all volume-type promotions on HFSS products in 2022 (32). These two chains are the largest in the UK by market share, with one holding 28% and another 16% as of April 2026 (33). As the UK government’s timeline for the promotions regulations slipped repeatedly during the early 2020s, both supermarket chains reaffirmed their voluntary commitments, which were justified by stated aims to improve their customers’ access to healthier food (32,34).

Of paramount concern when implementing new public health policy, whether at the governmental or corporate level, is the impact on the public. Understanding how the policy shapes shopping behaviours across different consumers, and how they perceive the policy, is key to judging its effectiveness and acceptability. This information is crucial for policymakers in the UK deciding whether the promotions regulations will remain in place, and for those beyond the UK who may also be considering implementing the regulations for the first time. A significant area of concern with the promotions regulations is how they impact the cost of food shopping, particularly for lower-income households and families who may rely on bulk buying (18). More crucially, however, the cost-of-living issue also presents a pressing and unresolved ethical concern of whether promotions regulations are exacerbating food insecurity during an especially challenging economic period.

Existing international literature on policies to alter grocery retail environments suggests the possibility of broad, yet contextually contingent, public acceptability depending on consumer perspectives (35). Previous research, for example, showed that taxation of Sugar Sweetened Beverages, a fiscal public health policy measure, has had mixed degrees of public acceptability globally, influenced by factors including beliefs about policy effectiveness, economic and socioeconomic benefit, and mistrust of industry (35).

In the UK, some research has explored consumer attitudes and behaviours specifically in relation to the placement component of the regulations. Two studies suggest that the placement regulations have potential to effectively shift consumers towards healthier food choices (15,36). Another study exploring women shoppers’ perspectives (37) found that the legislation was broadly acceptable if a shopper’s ability to purchase HFSS items was preserved; that the regulations were likely to have more impact on shoppers who did not plan their food shopping in advance; that the affordability of healthy food mattered as much as, or more than, the legislation itself; that many participants saw healthy eating ultimately as a matter of individual responsibility; and that both government and retailers could do more to help consumers make healthier choices.

No research has yet examined consumers’ perspectives and behaviours relating to restrictions on volume-type price promotions on HFSS foods. This dearth applies to the promotions regulations, and to the two large supermarket chains’ voluntary promotions restrictions. Given that England is the first country globally to introduce promotions regulations and the long-term future of the policy is unclear, this research takes up an important opportunity to evaluate the policy while in place and inform future implementation of promotions regulations in England and elsewhere. To address these gaps in knowledge and inform public health policymaking in grocery retail environments globally, we interviewed consumers who regularly shop in England’s supermarkets. We aimed to explore perspectives and behaviours towards volume-type price promotions on HFSS foods and restrictions on their use.

## Methods

### Participant Recruitment

We recruited a demographically diverse group of 31 individuals who met the following criteria: [1] aged 16 or over and [2] a regular shopper in any supermarkets in England including, but not necessarily, the two supermarkets that introduced voluntary promotions restrictions.

Participants were recruited online via Facebook and Instagram, the two largest social media platforms in England alongside YouTube. Facebook users lean towards the 35+ age group while Instagram users are younger on average (38), so we recruited on both platforms to reach a diverse participant group according to age. We advertised the study using bespoke social media posts, that were “boosted” through the Meta Ads platform. Individuals interested in the study were invited to click on a link embedded in the social media post to fill out a short online questionnaire, which asked a range of demographic questions. From the eligible individuals who expressed interest in participating in the study, we purposively recruited a diverse sample across gender, ethnicity, age, geographic region, and the job of the highest earner in the household (used as a proxy for socio-economic status, as per the UK census) (39).

We used an Information Power approach (40) to decide when to conclude participant recruitment. In line with this approach, we considered the relevance of participants’ experiences to the research question, the depth and richness of interview data, and the extent to which the collected data provided sufficient insight to address our research aims. Two-thirds of the way through recruitment when our data had reached potentially sufficient depth, we presented demographic data on our participant group to our Patient and Public Involvement Panel to discuss potential demographic gaps. The panel emphasised the value of bringing in older participants and individuals in caregiving roles to interview, and these observations informed the remainder of the recruitment phase.

### Data collection

Semi-structured interviews were conducted online (via MS Teams). At the start of each interview, the lead interviewer confirmed the participant’s understanding of the definition of HFSS foods according to the Nutrient Profiling Model, and of volume-type price promotions. Conversations were then guided by an interview schedule (in Supplementary Material) that introduced four main conversation topics relevant to our research aims: **i)** participants’ regular shopping habits, constraints and values connected to food, including experiences of the cost-of-living crisis; **ii)** participant perspectives and behaviours towards volume-type price promotions; **iii)** participant perspectives and behaviours towards restrictions in the use of volume-type price promotions; and **iv)** participant perspectives of the two supermarket chains’ voluntary restrictions on volume-type price promotions. The interview guide was developed by the research team, and confirmed with a Patient and Public Involvement panel. The panel included seven people, recruited for diversity of shopping experience and demographic characteristics to support the study.

Interviews took place from January – July 2026, lasted 17-48 minutes, and were conducted by the lead researcher (NE). Each interview was recorded and sent for professional transcription. After each interview, participants received a £25 supermarket e-voucher as remuneration for their participation.

All participants gave written informed consent to participate. Ethics approval was obtained from the Social Science and Humanities Research Ethics Committee at the University of Cambridge (approval number: 25.424). The study abided by the Declaration of Helsinki, Research Governance Framework for Health and Social Care and Data Protection regulations.

### Data Analysis

All transcripts were anonymised then analysed inductively, allowing for unexpected conclusions to arise from the data. The cost-of-living crisis was additionally utilised as a “sensitising concept” (41) throughout. This context provided a pre-defined analytic lens relevant to our enquiry through which the data were interpreted.

Data analysis was led by NE, and involved MW and JA throughout. NE is an early-career social science and public health researcher with experience conducting critical qualitative research in the context of dietary public health. MW and JA are both professors in public health with specialisms in diet and food systems transition. Our research team approached this project from a position of ongoing investment in improving public health via food systems transition, and an aim to support public health policy. The team additionally shares a commitment to policy that effectively tackles inequalities related to diet and health; we therefore began this project with an interest in addressing concerns relating to public health and policy studies amidst the ongoing cost-of-living crisis.

Transcripts were initially read for familiarisation by NE. At this stage, an initial codebook containing 151 codes reflecting all points made by participants was produced. The transcripts were then uploaded into NVivo Data Analysis software for inductive thematic analysis conducted by NE.

Transcripts were coded using the initial codebook, which was then iteratively edited to refine definitions as the coding progressed. Once all transcripts were coded, initial themes were generated by NE capturing key messages from the interviews. These themes were then reviewed and analysed in detail with MW and JA, who each additionally read one interview transcript in full. Themes and constituent quotes were also shared with our Patient and Public Involvement panel and with all co-authors to discuss and agree shared meaning. Both review stages of the initial themes required only small changes to theme descriptions for clarity. Transcripts are not availably publicly to protect the anonymity of participants. However, a quotation catalogue pairing each theme with an extended selection of exemplar codes and quotes is attached in supplementary material.

## Results

We interviewed 31 participants, predominantly women (n=20) and adults under 35 years (n=19), with ages ranging from 16 to 65+. Most were White (n=19), with the remainder Asian (n=7), Black (n=4) or Mixed ethnicity (n=1). Participants were from all nine English regions, most commonly Yorkshire (n=7) and the North West (n=6). Table 1 summarises the demographic characteristics of the participant group.

**Table 1.** Demographic characteristics of participants (N = 31)

| **Demographic characteristic** | **Number of participants** | **% of total participant group** |
|---|---|---|
| **Age group** |  |  |
| 16–24 | 8 | 25.8 |
| 25–34 | 11 | 35.5 |
| 35–44 | 4 | 12.9 |
| 45–54 | 3 | 9.7 |
| 55–64 | 2 | 6.5 |
| 65+ | 3 | 9.7 |
| **Gender** |  |  |
| Man | 10 | 32.3 |
| Woman | 20 | 64.5 |
| Non-binary | 1 | 3.2 |
| **Ethnicity** |  |  |
| White | 19 | 61.3 |
| Black | 4 | 12.9 |
| Asian | 7 | 22.6 |
| Mixed | 1 | 3.2 |
| **Region of residence** |  |  |
| London | 5 | 16.1 |
| East of England | 1 | 3.2 |
| South East | 3 | 9.7 |
| East Midlands | 1 | 3.2 |
| North East | 5 | 16.1 |
| North West | 6 | 19.4 |
| West Midlands | 2 | 6.5 |
| Yorkshire | 7 | 22.6 |
| South West | 1 | 3.2 |

Of the 31 shoppers interviewed, and according to interpretation of the lead interviewer (NE), 17 (55%) broadly supported the restrictions, 10 (32%) opposed the restrictions, and 4 (13%) were undecided. From our qualitative analysis of interview data, five themes were generated. We describe the themes in turn with results structured by **i)** Theme title, followed by **ii)** a high-level summary of the theme’s key points, **iii)** selected quotations displayed narratively, **iv)** a description of how the theme advances understanding of consumer perspectives and attitudes towards volume-type price promotions and restrictions on their use.

All quotations related to the themes are additionally presented in Table 1, supplementary material. In the main text all participants are referred to using pseudonyms appropriate to gender and ethnicity.

### Theme 1: Shopping During a Cost-Of-Living Crisis

This theme captures key context regarding the cost-of-living crisis that permeated all interview conversations about food shopping, and therefore about the promotions regulations. When asked about their current shopping habits, participants overwhelmingly expressed feeling financial strain due to the cost-of-living crisis. The impacts of the cost-of-living crisis cut across perspectives and behaviours relating to food purchasing and other types of shopping. For some, this context had led to running short of cash at the end of each month, or budgeting so much that they only purchased from reduced-price sections of supermarkets. For others the impact was smaller, manifesting as changes in typical food purchases (e.g. buying only apples and bananas, and cutting out berries). Notably, the experience of financial precarity had pushed some HFSS products (namely chocolates) into a category of inaccessible “luxury” for some shoppers. It also made the affordability of food a policy priority to many interviewed.

For Ruth, the cost-of-living crisis meant that her budget tightened at the end of each month, forcing her to restrict her food purchases:

> Towards the end of the month, when the money’s like a little bit tight… then my mind is like, okay, you have to ration out. Because when you have a lot of money, you can always say, “Oh, I’ll just, I can buy this and it will like, last for later”. But like, when you have limited amount of money, then you’re kind of forced to actually stick to it. So yeah, I would say sometimes I’ll be like, okay, that’s for next month, kind of thing. I don’t think I can afford this this month.

Adjusting to the cost-of-living crisis in recent years, Maria described how:

> The cost of food price has definitely changed the way I shop…I don’t just buy things just because I think, oh yeah, they look nice. I don’t do that anymore.

Relatedly, for Lina, adjusting to the cost-of-living crisis meant not buying her preferred fruits anymore:

> I love blueberries. I don’t buy blueberries because the price of blueberries is just ridiculous. Any fruits which are not apples or bananas have been out of my sort of…price range. So I don’t buy them, even though I like them I don’t buy them.

For others, the cost-of-living crisis led individuals to pursue cost-saving strategies, as Lois explained:

> I don’t have, like, a weekly budget, but rather I try to look for the best deals and try to keep prices to a minimum but order enough food for me. So, I’m always ordering, like, the cheapest supermarket brand of everything.

Anne, on the other hand, described her strategy of only shopping in the reduced section at nighttime:

> [I shop] usually at night, like in the evening because I know like some of the reduced products usually are later, at the end, so I… usually choose from the clearance section where there is like a sticker on all of them. So I think like most of the products from there like always suit my budget. [Laughs]

Alongside the heightened anxiety that the cost-of-living crisis produced in the context of food shopping, its strains altered shopping behaviours, pushing individuals to seek out price promotions where possible. It also impacted which foods were considered luxury, with some HFFS foods such as chocolate falling into that category, but also more expensive healthy foods, such as berries.

### Theme 2: The Loss of a Valuable Tool

Some consumers viewed volume-type price promotions favourably as a helpful tool for buying HFSS foods, and were therefore not supportive of the regulations. These consumers described price promotions as being particularly attractive to those who, for example, routinely host guests and want to offer “treat” foods; who strategically stockpile long shelf-life items when they’re on offer; who need to prepare children’s lunchboxes; who enjoy experimenting with new food items they wouldn’t otherwise buy; or who are neurodivergent and prefer HFSS foods because they find them less stimulating to eat. These shoppers described HFSS foods as having qualities beyond being less healthy that they valued for a variety of non-health-related reasons, such as playing social roles or saving money.

Dom expressed concern that the regulations would disadvantage people tasked with preparing children’s lunchboxes. Reflecting on his mother’s use of HFSS foods in his lunchboxes when he was a child, he explained:

> My mum was also unemployed when we were growing up and I think she did stock up on things that you would have for kids’ lunch boxes, for example, which sometimes are like high in fat, sugar, salt. I don’t know what kids eat these days, but … in my day, [it was] sandwiches, a pack of crisps and a fruit. And that pack of crisps gets expensive. And they last forever.

Also considering price promotion use and HFSS consumption at home during her childhood, Aya explained that:

> Obviously as a working-class household, my parents would try and save up money as much as they can. Growing up, my mum would just hide away some snacks from us so we didn’t eat them all at once basically and just enjoy them more when we actually wanted it.

Mirroring Dom and Aya’s reflections, Judith remembered using HFSS snack foods to assist with packing her children’s lunches when she was a single parent:

> I was a single parent for a few years when my kids were small and having to do four packed lunches, I was always looking out for what was on offer that I could put in lunches for school and that probably would have been biscuits like Clubs, Penguins, that sort of biscuit just to fill up lunch boxes really because it was cheaper to buy that kind of thing because it was never anything healthy that was on offer.

Steph, a mother of two children who valued the possibility of using volume-type price promotions to stockpile long-lasting food, explained:

> I think [the promotions regulations are] a ridiculous idea only because, like I say, I use it to stockpile. And it does help give you the relief because everybody knows everything is becoming so much more expensive and you just have to do what you have to do.

Lina did not have children to shop for, but was regularly responsible for hosting guests in her home, and spoke of the value of accessing chocolate on offer to prepare for hosting:

> You know if someone was invited [to my house…I would offer] some Belgian chocolate. Everyone likes Belgian chocolate but it’s really expensive when you’re buying Belgian chocolate just to have it [alone].

Kelly, on a different note, explained that she is neurodivergent and prefers to eat HFSS foods over some basic ingredients such as fruits, because the texture is more reliable:

> I’m neurodivergent, so it’s very inconsistent [texture] obviously from even like, berry to berry, for example, in the same pack.

Dom, speaking about the value that HFSS volume-type price promotions have had in his adulthood, explained how deals facilitate his housemates’ social engagement with each other via experimentation with new foods they otherwise wouldn’t be encouraged to buy:

> My housemates sometimes get like pre-made sauces for pasta, which are kind of on a deal all the time. It does make sense. So, you sort of go around trying them all, like two-for-one.

For these individuals who recognised the social value and the caregiving burdens eased by HFSS foods, volume-type price promotions were seen as a positive force, and their restrictions were met with negative or ambivalent perspectives.

### Theme 3: Promotions as a Challenging Force to Resist

Other shoppers supported the regulations, sharing the view that volume-type price promotions strongly encourage, or even manipulate, consumers into making HFSS purchases that are often unplanned and regretted. Some shoppers reported being able to resist the temptation of using volume-type price promotions, adopting strategies such as adhering to a strict shopping list, only shopping online, reflecting on whether the volume-type price promotion is offering genuinely good deal to them, or reflecting on whether the food on offer is of sufficient nutritional value. Others found it much harder to resist volume-type price promotions – particularly shoppers with less self-perceived control over impulse purchasing, or those with children. These shoppers, alongside individuals conscious of safeguarding their health due to illness or aging, tended to be more forthrightly supportive of the restrictions as an aid to avoid regretful impulse purchasing.

When explaining his support for the regulations, Jim referred to his increased cognisance of food purchasing in older age:

> I’m [mid-sixties] next month, my wife is [mid-sixties] in summer and we’re aware of the fact that the only things we can do to stay healthy are keep moving and eat well, you know, physical health. So, it’s half of our existence, in a way, half of our survival is based on what we’re going to eat.

Conscious of his efforts to manage diabetes, Arran justified his support for the restrictions saying that:

> I would just say that I think for me, I would prefer healthier food because I have diabetes so I always prefer healthier food, even though the other food which is not healthy is more tempting and more tasty, but I think I would like to have more offers on healthier food than crisps or chocolates.

Many participants expressed support for the restrictions due to an awareness that volume-type price promotions encourage regretful food shopping purchases. Josh, for example, explained:

> It can be frustrating when I get back [from shopping] and I eat and then I’m like, why have I spent all this money on food that I didn’t want? Essentially, I was just hungry and it was a quick fix. But now that I’ve actually eaten, if I was to go and do that shop again, I’d buy actual healthy food.

Similarly, Dom said:

> Something that I notice while I’m shopping, is when I go to get Lindt dark chocolate and it sometimes is like two-for-one, or three-for-two, or Tony’s Chocolonely, and then I will get it when I see it’s on offer, even if I didn’t go to the shop for it, because I know that that is like an ephemeral bargain, even though it may not be. I have been burnt before.

Echoing Josh and Dom’s views, Harriet explained her support for the restrictions, as they discourage purchases of sugary foods that she wants to eat less of:

> [The restrictions] just make it that much easier to not eat so much sugar, for me…If it’s a really good deal and then, I don’t know, the lizard part of my brain is like, oh, I’m never going to get that again, I need to get it. Then yeah, I do sometimes. [laughs]

Mariam, recalling conversations she had with her mother about volume-type price promotions when she was younger, explained that:

> My mum…she’d always encourage me and my younger sister, you know, “When you’re out, don’t fall for these sort of deals. You need to take care of yourself”. So, she sees it [the restrictions] as more of a positive sort of thing.

Among participants who reported that volume-type price promotions steered them toward less healthy purchases, some described strategies they used to resist these influences when shopping. Leaning on online shopping to avoid in-person supermarket deals, Hannah explained:

> I used to do quite a lot of, well most of my shopping through delivery, through an app. I would usually not take advantage of [buy one, get one free] offers when I was shopping in that way. I was kind of more, I was less likely to be impulsive when I was shopping for delivery.

Similarly, Deanna shared:

> If I do online shopping, I might like stick with the list. It’s really dangerous for me if I go by myself, like if I be there with my own, doing like face-to-face shopping, so I always like… When you see some promotions or you see something that, “Oh, I haven’t tasted for some, quite some time,” and then you kind of like put it in your basket and then you just realise, oh I’ll spend overboard, more than £50 per week so, yeah.

Describing the reflection strategies he draws on when faced with price promotions in general, Luke said:

> My main three things is, do I actually want it? Like, would I buy it if it wasn’t on sale? Then how big of a sale is it?…Then it’s just like, how good is it for me? Because I’m not going to be buying an obscene amount of unhealthy stuff to eat.

While some shoppers reported an ability to avoid the influence of volume-type price promotions, many others found the offers harder to resist. Robert, who expressed difficulty avoiding impulse purchasing due to having ADHD, explained:

> I haven’t got that much money, but my eyes just, like, glisten, glaze over and like, oh, I can buy this, and this, and this, and this. And I can get the cat this, and this, and this, and I overspend whenever I get money. So, I’ve always been the same. Everything I do is excessive and then I always struggle later on because I haven’t got the money to buy the basics after that.

Josh similarly stated:

> I’m not very good with budgeting in general because I have ADHD. So when I’m in the shop sometimes if I’m trying to follow a list or a budget, no matter whether I’ve made a list, no matter if I’ve eaten before, I will end up leaving with some rubbish anyway. [The ban] just decreases the amount of rubbish I end up buying.

Carys, speaking to the experience of shopping alongside children, said:

> I do find, especially with children, the more we have, the more we eat. So, I don’t think the deals, well, particularly on food that we’ll consume very quickly, like crisps in packets or biscuits, things that are high energy that children will eat a lot of or will just eat mindlessly and not sort of part of a meal. I think the more we buy them there, I find we just consume it more quickly.

Individuals who felt that volume-type price promotions influenced them, against their will, to purchase less healthy foods tended to hold negative perspectives towards these promotions. They described adopting strategies to avoid or minimise their exposure to, and influence by, volume-type price promotions, and generally expressed positive perspectives towards restrictions on their use.

### Theme 4: Restrictions as a Drop in the Ocean of Food Retail Problems

In the period when these interviews took place, after implementation of the government ban, there was still a widely held sentiment that the retail food environment remains challenging to navigate as a consumer seeking affordable, healthier foods. While many participants supported the restrictions, almost all stressed that barriers to healthy eating went far beyond the impacts of volume-type price promotions alone.

Participants therefore made suggestions for additional healthy food policies to be implemented (e.g., subsidising healthy food, regulating convenience stores as well as supermarkets). Most prominently in this theme, consumers described the impact of the volume-type price promotion restrictions (government and voluntary corporate) on food purchasing as trivial compared to the sway of other price promotions, particularly those offered within supermarket loyalty card schemes.

Expressing that the restrictions feel like an insignificant measure when it comes to making food retail environments healthier, Arran explained:

> It’s not like it can impact a lot but it is something, it’s better than nothing.

James stated:

> I’m disappointed that it’s such a narrow policy.

Hannah, explaining the triviality of restricting volume-type price promotions alone, said:

> I kind of feel like BOGOF offers were never really real anyway. Like the product is kind of overpriced in the first place and that’s why that product’s on offer.

Making additional policy suggestions, Harriet proposed that the government could:

> [restrict volume-type price promotions in] convenience shops as well, I think that would make a huge impact.

Kelly considered that:

> [if] there was a way that they had to make healthier alternatives cheaper, then I would absolutely vote for that.

Jonny, supporting more nutrition education, offered:

> I guess it’s just a case of education and like empowering people to know that they can do that and why it’s really good for them long term health wise.

Speaking to the proliferation and influence that loyalty card schemes now have over food purchases, Robert explained:

> It used to be advertised like, get a [supermarket loyalty card], blah, blah, blah, but now it’s really advertised. They’re really hammering home on the messaging with that.

While Arran stated plainly that, during shopping, he will:

> mostly go for the things which are on [supermarket loyalty card], like on offer.

Mariam and Lina are two participants who raised the topic of loyalty card schemes when discussing the two supermarket’s voluntary restrictions on volume-type price promotions that preceded the government regulations. Mariam explained:

> [Re. the two supermarket chains’ voluntary restrictions] With [supermarket] in particular, I feel like because they have their loyalty programme as well, and the [loyalty card] points, it makes more sense for them to do something like that. They’re already reducing prices, if that makes sense, in a way. So like, getting rid of it a couple of years ago, well, more than a couple of years ago, it makes sense in a way.

With a similar air of scepticism for the supermarkets, Lina expressed:

> I didn’t know that they’d done that [the two supermarket chains’ voluntary restrictions], didn’t know about the policy, so I think it’s bollocks^1^…I don’t think it does make any sense in terms of the way they’re promoting it. So they say it’s because they want to improve our health…they’re just trying to reduce their costs in a way.

These participants were sceptical that promotions regulations will make a real difference as a standalone policy. However, they supported the idea of public health policy to make food retail environments healthier in general, which lent itself to a range of positive perspectives towards restrictions.

### Theme 5: The Restrictions Igniting Political and Philosophical Views

Talk of the government’s ban on volume-type price promotions compelled some participants to share, and at times challenge, their own political and philosophical views on government public health policy intervention. Topics raised included questioning whether the ban is unacceptably paternalistic, and some scepticism over the power that food industry actors hold over determining what food is made available in supermarkets and how it is priced. Some participants viewed the restrictions as paternalistic, particularly in the context of the cost-of-living crisis where shoppers are already feeling constrained in their food choices. However, of these shoppers, a proportion still on balance supported the policy for offering health benefits.

Noah, an example of a participant who is generally sceptical of public health food policy on grounds of paternalism, but supported the government volume-type price promotions restrictions, stated:

> I guess, on a personal level I’m against the nanny state aspect of it…But I can see the merits of it, I guess,…Because I guess an example, with my partner being a primary school teacher in… I’m actually in what would be classed as the low-income area of [north western city]. She’s in a worse lower, low… You know, income area. And to know that she teaches 6-year-olds who don’t really have teeth because of the sugar intake. So I can see the merits of it, of course.

Weaving in reference to strains from the cost-of-living crisis, Carys explained:

> By and large, I think most people, us included, we really are watching the pennies and shopping is a huge part of our budget and it is getting more and more expensive. It’s quite alarming how expensive everything is. So, in some ways I feel like it’s a bit patronizing or paternalistic to have someone dictate how things are sold and the cost and so on… But if it’s just limited to very high fat, high sugar products, I would probably be supporting that, because there are hopefully other alternatives or there’s still a way to buy it cheaply.

Maintaining a more anti-regulation view that was reinforced by cost-of-living pressures, Steph explained:

> I just feel cost of everything is going up. Bills, clothing, everything is going up. One thing that you kind of hope that you would have some ability to control is the price of food, but I just feel like these companies are just taking us and ripping us off half the time…But yeah, I do genuinely feel that food is one thing that [the government] shouldn’t mess with the prices of.

This captures shoppers’ political and ambivalent perspectives towards the restrictions, particularly relating to paternalism. Notably, when shoppers discussed the strains felt from the cost-of-living crisis, this sometimes prompted, such as with Carys, anti-paternalism views.

## Discussion

### Key findings

This is the first study we are aware of to explore consumer perspectives on restrictions on price promotions. We conducted interviews with 31 adult supermarket shoppers in the UK. We identified five themes overall; two (*The Loss of a Valuable Tool* / *Promotions as a Challenging Force to Resist*) that directly described consumers’ relationship to the regulations, and three (*Shopping During a Cost-Of-Living Crisis*, *Restrictions as a Drop in the Ocean of Food Retail Problems* / *The Restrictions Igniting Political and Philosophical Views*) offering context for understanding how consumers relate to the wider context of retail food environments and healthy food policy in England.

Our findings demonstrate how consumers’ perspectives and behaviours towards HFSS foods, and towards restrictions on volume-type price promotions, are shaped by diverse life circumstances. Different consumers use price promotions differently; some respond impulsively by using the promotions at times against their longer term preferences, some use price promotions purposefully to save money, and others tactically resist price promotions due to health concerns or because they stick to pre-defined shopping lists.

Support for the restrictions outweighed opposition and stemmed largely from a shared perception that volume-type price promotions exert a powerful, hard-to-avoid influence on purchasing decisions that steers shoppers towards purchasing more HFSS foods.

Participants that were opposed to the restrictions provided various rationales. Some drew on the various forms of social value that participants placed on HFSS foods, others noted the stockpiling and money saving potential of price promotions, and some opposed the restrictions due to political philosophy, e.g., based on a dislike of policy interventions perceived as paternalistic.

Participants expressed considerable scepticism that either the voluntary or mandatory restrictions would meaningfully raise consumption of healthier food. This perspective was largely because both approaches were seen as tackling minor influences on purchasing relative to other pricing strategies, particularly the discounts offered by supermarket loyalty card schemes. Indeed, in recent years, loyalty card promotion use in England’s supermarkets has proliferated (42).

Participants also viewed the corporate voluntary restrictions with scepticism, reflecting a broader distrust of supermarkets’ motives within the food retail environment. Given the scale at which less healthy foods are otherwise promoted in retail supermarket spaces, participants tended to interpret voluntary action as driven by commercial rather than public health interests, leaving corporate restrictions viewed more negatively than government promotions regulations.

### Contributions to existing literature

Our findings agree with the mechanistic assumption underpinning the rationale for the government promotions regulations; consumers overwhelmingly reported that volume-type price promotions exert a strong influence on consumer purchasing, encouraging purchases of less healthy foods that many consumers later regretted (15). Relatedly, our participants reported that restrictions on volume-type price promotions shift consumer purchasing away from HFSS foods. These findings additionally corroborate past research on consumer perspectives of the government’s Placement regulations (15), indicating that public support falls moderately in favour of both the these retail policies that aim to support healthy eating.

This study contributes to understanding the equity implications of implementing the promotions regulations. For example, our findings add detail to the characteristics of people who tended to benefit from and support the restrictions (individuals with impulse control difficulties, including some with ADHD or those shopping in the company of children, and people who were elderly or living with long-term health conditions). Our findings – and the perception that promotions can be manipulative and hard to resist – add nuance to prior suggestions that individuals who are able to avoid volume-type price promotions do so as a function of individual “motivation” (15), and instead suggest that consumers’ relationship to volume-type price promotions, and whether these promotions drive HFSS purchasing, is shaped by a range of life circumstances largely beyond individual control.

This study adds to knowledge addressing the intersection of the cost-of-living crisis and the promotions regulations. Broadly, the study reconfirms that cost-of-living concerns remain at the forefront of consumer priorities, consistent with their prominence in media discourse and with past research indicating that most people simply want access to affordable, healthy food (15,43). Furthermore, while existing literature associates reduced financial access with higher HFSS purchasing (43), we found that participants described the strains of the cost-of-living-crisis as having pushed some types of HFSS foods, such as chocolate, into the category of luxury goods for them. This points to a more complicated relationship between socioeconomic status and HFSS purchasing than has been established in previous literature, which reports that lower socioeconomic status is associated with increased HFSS purchases (36).

Regarding the ethics of restricting volume-type price promotions on HFSS foods, this study extends beyond the cost-of-living crisis concerns and into broader observations regarding the policy’s impacts on consumers. The study suggests characteristics of some who could be advantaged (individuals with health concerns and or/those who find it harder to resist impulse buying HFSS foods and foods on offer), and disadvantaged by the restrictions (individuals who have a habit of stockpiling foods, and individuals in domestic labour or caregiving roles such as feeding children or hosting guests at home). Previous literature indicates that public acceptability of public health policy is contingent on the balance of the policy’s perceived social benefits versus its disadvantages (35). While confirming that the policy has advantages to individuals, this study also begins to fill this gap in knowledge on policy disadvantages. Our findings emphasise that for a non-trivial proportion of individuals, HFSS foods are important for community and social life. They alleviate burdens of care within domestic spaces that are often gendered (44), which may explain why the shoppers we interviewed value accessing them on volume-type price promotions.

Lastly, we extend prior findings that consumers regard the government promotions regulations as a “good first step” (15,43,45) towards transitioning to heathier retail environments. This study indicates that restrictions are indeed a good, but relatively modest step in this transition. The reported influence of loyalty card price-promotion schemes renders other forms of promotions, such as volume-type price promotions, relatively insignificant in comparison to this developing form of food retail promotion. (41)

### Strengths and limitations

To our knowledge, this is the first study globally to examine consumer perspectives on volume-type price promotions on HFSS foods and the restrictions in their use. Owing to the in-depth interview format, we were able to uncover some specific circumstances influencing shoppers’ perspectives and behaviours relating to the restrictions, increasing understanding of how individuals are differentially impacted by the policy.

Our participants included a broad distribution of individuals across geographic and demographic groups, including individuals from a range of economic backgrounds, individuals with disabilities, working carers, individuals who were unemployed or had recently experienced a period of unemployment, young families, multi-generational households, individuals living alone, and those in house shares. We attribute this diverse sample to our social media recruitment strategy, which allowed us to screen and purposively select participants. This strategy also enabled us to engage many participants who stated in interviews that they had never previously participated in public health research, and who were therefore less likely to hold views relatively uninfluenced by “conditioning” to public health ideas and values (46).

However, in sampling for diversity our sample will not be representative of the wider population and it would not be appropriate to infer population level views from our research findings. Relative to the general population, we note an overrepresentation of women and of individuals in the 25–34 age group. Online recruitment may have biased our sample to younger adults. Recruiting exclusively via social media we excluded some of the 27.3% who do not use Facebook and the 44.2% who do not use Instagram (47).

Furthermore, a limitation of sampling for diversity is that we did not have the opportunity to explore in-depth the experiences of any homogenous group. For example, an interview study exclusively with full-time carers may uncover more knowledge about how the regulations impact this group. We also did not interview any participants experiencing extreme financial precarity or homelessness, who may engage with HFSS foods, volume-type price promotions, and the restrictions in different ways. Findings from our sample group suggests that shoppers are not typically severely financially impacted by the restrictions. However, we cannot say with certainty that some individuals who were not included in our study do not experience more adverse consequences.

Our analysis was strengthened by the complementary expertise of our co-authors in critical qualitative research and public health nutrition. However, as our reflexivity statement notes, the team’s commitment to food systems change and to policy that tackles diet-related inequalities may have shaped how we interpreted the interview data. To mitigate this, we told participants that we were as interested in critiques of the regulations as in expressions of support, and we have tried to set out the policy’s potential disadvantages transparently, with the aim of ultimately strengthening it.

### Implications and suggestions for further research

There are several implications relevant to the promotions regulations, and to public health policymaking in the UK and beyond. By identifying precise reasons why individuals may or may not support promotions regulations based on their individual circumstances, the study findings can inform whether policymakers outside the UK wish to implement promotions regulations in food retail settings. Most pertinently this study highlights the disadvantages caused to some by the promotions regulations, which should be a priority to address. In our interviews, HFSS foods were described as being bound up with community, social life, and the everyday work of caring for others. The study gave voice to individuals, many in gendered domestic and caregiving roles, who are modestly but meaningfully disadvantaged by the promotions regulations. In future, more attention to building the social and caring functions of food into policy design and engaging affected groups in policy development is recommended (44,48). Policymakers could also consider complementary policies that alleviate the burdens of care and domestic labour for individuals in domains outside of food shopping, so that healthier food retail environments do not require those carrying these burdens to disproportionately absorb the cost. More broadly, government impact assessments for future public health policies could investigate from the outset how the policy will work differently for different groups.

This study also confirms the central role of cost-of-living in influencing consumer perspectives on healthy food policy in the UK. Answering ongoing calls to improve the affordability of healthier foods overall (49) remains a highly desired policy approach in the wake of the cost-of-living crisis, and addressing this first could in turn improve acceptability of other public health policies that influence food pricing.

Consumers perceived the restrictions as a relatively minor intervention compared to the influence of other price promotion strategies, particularly loyalty card schemes. This suggests a need to extend promotions regulations to loyalty card discounts and other price promotion strategies such as temporary price reductions, which evidence indicates are used mostly on unhealthy foods (50,51). The scepticism expressed by consumers towards corporate motivations for implementing voluntary restrictions also suggests that mandatory measures are more likely to command greater public acceptability, or at least that voluntary corporate restrictions are an uncertain substitute for regulation in public health policy.

Additional qualitative research should prioritise groups we did not reach, including people experiencing extreme financial precarity or homelessness and those not active on social media. Moreover, quantitative research should be undertaken using loyalty card data to understand whether retailers have indeed substituted volume-type price promotions with loyalty card promotions, whether this is patterned by socio-demographic factors and public acceptability of regulating loyalty card promotions. Finally, we recommend additional research to explore more thoroughly how consumers perceive and respond to loyalty card promotions.

## Data Availability

The full dataset for the present study are stored in a secure drive to protect participant anonymity.

https://zenodo.org/records/25304540?token=eyJhbGciOiJIUzUxMiJ9.eyJpZCI6ImI4MWE4MGM4LTk4YTctNDM5My1iNTdjLTIwNWI5YmM4NjVhYSIsImRhdGEiOnt9LCJyYW5kb20iOiI1ODBjZmE4NGY5YWIyOTExMjgyNTdhMmY3NjYxN2M2NSJ9.h5Dx4bpX09Q8jg4vbB5Y-9lO5035lw5Up5Orgq-rFRU64xMldBWWAEmgzANQO8_1609jtJ3774dWHpwUi8eiTQ

## Acknowledgements

Thank you to the interview participants and to the SHOP PPI panel members for offering their time towards this study, and for sharing their experiences.

## Footnotes

1 This is a local expletive used to describe something negatively.

## References

1. Dangour AD, Mace G, Shankar B. Food systems, nutrition, health and the environment. Lancet Planet Health. 2017 Apr 1;1(1):e8–9. doi:10.1016/S2542-5196(17)30004-9 PubMed PMID: 29851593.

2. White M, Aguirre E, Finegood DT, Holmes C, Sacks G, Smith R. What role should the commercial food system play in promoting health through better diet? BMJ. 2020 Mar 17;368:m545. doi:10.1136/bmj.m545

3. GOV.UK. GOV.UK [Internet]. 2025 [cited 2026 Dec 2]. Food statistics in your pocket. Available from: https://www.gov.uk/government/statistics/food-statistics-pocketbook/food-statistics-in-your-pocket

4. Dimbleby H. National Food Strategy [Internet]. 2021 [cited 2026 Apr 28]. The National Food Strategy. Available from: https://www.nationalfoodstrategy.org/

5. Sasse T, Metcalfe S. Tackling obesity: Improving policy making on food and health [Internet]. 2029 Jun [cited 2026 Apr 28]. Available from: https://www.instituteforgovernment.org.uk/publication/tackling-obesity

6. Webb P, Benton TG, Beddington J, Flynn D, Kelly NM, Thomas SM. The urgency of food system transformation is now irrefutable. Nat Food. 2020 Oct 1;1(10):584–5. doi:10.1038/S43016-020-00161-0 PubMed PMID: 37128102.

7. Vogel C, Piernas C. The Retail Food Environment. Transforming Food Environments. 2022 Mar 21;63–78. doi:10.1201/9781003043720-5

8. Obesity Evidence Hub. Obesity Evidence Hub [Internet]. 2026 [cited 2026 Jul 5]. Junk food price promotions. Available from: https://www.obesityevidencehub.org.au/collections/prevention/new-approaches-restrictions-on-price-promotions

9. Pérez-Ferrer C, Auchincloss AH, Barrientos-Gutierrez T, Colchero MA, de Oliveira Cardoso L, Carvalho de Menezes M, et al. Longitudinal changes in the retail food environment in Mexico and their association with diabetes. Health Place. 2020 Nov 1;66:102461. doi:10.1016/J.HEALTHPLACE.2020.102461 PubMed PMID: 33039800.

10. Pineda E, Stockton J, Mindell JS. The Retail Food Environment Index and its association with dietary patterns, body mass index, and socioeconomic position: A multilevel assessment in Mexico. PLOS Global Public Health. 2024 Oct 10;4(10):e0003819. doi:10.1371/JOURNAL.PGPH.0003819 PubMed PMID: 39388394.

11. Taillie LS, Bercholz M, Popkin B, Reyes M, Colchero MA, Corvalán C. Changes in food purchases after the Chilean policies on food labelling, marketing, and sales in schools: a before and after study. Lancet Planet Health. 2021 Aug 1;5(8):e526–33. doi:10.1016/S2542-5196(21)00172-8 PubMed PMID: 34390670.

12. Backman B, Blake MR, Zorbas C, Chung A, Schulz S, Brown V, et al. Sustaining healthy food retail: do Australian and New Zealand government policies consider long-term change? Soc Sci Med. 2026 Feb 1;390:118876. doi:10.1016/J.SOCSCIMED.2025.118876 PubMed PMID: 41406660.

13. Backholer K, Sacks G, Cameron AJ. Food and Beverage Price Promotions: an Untapped Policy Target for Improving Population Diets and Health. Curr Nutr Rep. 2019 Sep 15;8(3):250–5. doi:10.1007/S13668-019-00287-Z PubMed PMID: 31300982.

14. Nakamura R, Suhrcke M, Jebb SA, Pechey R, Almiron-Roig E, Marteau TM. Price promotions on healthier compared with less healthy foods: a hierarchical regression analysis of the impact on sales and social patterning of responses to promotions in Great Britain. Am J Clin Nutr. 2015 Apr 1;101(4):808–16. doi:10.3945/AJCN.114.094227 PubMed PMID: 25833978.

15. Dhuria P, Lawrence W, Crozier S, Cooper C, Baird J, Vogel C. Women’s perceptions of factors influencing their food shopping choices and how supermarkets can support them to make healthier choices. BMC Public Health. 2021 Dec 1;21(1). doi:10.1186/S12889-021-11112-0 PubMed PMID: 34090410.

16. Worldpanel by Numerator [Internet]. 2026 [cited 2026 Dec 3]. GB Grocery Market Share | Worldpanel by Numerator. Available from: https://worldpanelbynumerator.com/insights/gb-grocery-market-share

17. ESA Retail. FMCG Trends [Internet]. 2023 [cited 2026 Apr 28]. The Ups and Downs of Supermarket Promotions. Available from: https://www.linkedin.com/pulse/ups-downs-supermarket-promotions-esa-market-research-ltd/

18. Bowie K. Ban on unhealthy “buy one, get one free” deals is “long overdue,” say experts. BMJ. 2025 Oct 8;391:r2119. doi:10.1136/BMJ.R2119 PubMed PMID: 41062167.

19. Department of Health and Social Care. GOV.UK [Internet]. 2023 [cited 2026 Apr 28]. Restricting promotions of products high in fat, sugar or salt by location and by volume price: implementation guidance. Available from: https://www.gov.uk/government/publications/restricting-promotions-of-products-high-in-fat-sugar-or-salt-by-location-and-by-volume-price/restricting-promotions-of-products-high-in-fat-sugar-or-salt-by-location-and-by-volume-price-implementation-guidance

20. UK Government. Department of Health & Social Care [Internet]. 2021 [cited 2025 Nov 16]. Restricting promotions of products high in fat, sugar and salt by location and by price. Available from: https://www.gov.uk/government/consultations/restricting-promotions-of-products-high-in-fat-sugar-and-salt-enforcement/restricting-promotions-of-products-high-in-fat-sugar-and-salt-by-location-and-by-price-enforcement

21. Francis-Devine B, Booth L. High cost of living: Impact on households. House of Commons Library [Internet]. 2026 [cited 2026 Oct 13]. Available from: https://commonslibrary.parliament.uk/research-briefings/cbp-10100/

22. Harari D. The impact of food inflation on the cost of living. House of Commons Library [Internet]. 2026 [cited 2026 Dec 3]. Available from: https://commonslibrary.parliament.uk/research-briefings/cdp-2026-0004/

23. Atas N, Dabrowski V. Understanding the Cost-of-Living Crisis in the United Kingdom. Soc Policy Adm. 2025 Mar 1;59(2):195–6. doi:10.1111/SPOL.13124;JOURNAL:JOURNAL:14679515;ISSUE:ISSUE:DOI

24. Stone RA, Brown A, Douglas F, Green MA, Hunter E, Lonnie M, et al. The impact of the cost of living crisis and food insecurity on food purchasing behaviours and food preparation practices in people living with obesity. Appetite. 2024 May 1;196:107255. doi:10.1016/J.APPET.2024.107255 PubMed PMID: 38367913.

25. Davies C. The Guardian [Internet]. 2016 [cited 2025 Nov 16]. Childhood obesity: May government diluted plans, claims Dispatches. Available from: https://www.theguardian.com/society/2016/oct/30/childhood-obesity-may-government-diluted-plans-claims-dispatches

26. Department of Health and Social Care. Childhood obesity: a plan for action [Internet]. 2016 [cited 2026 Dec 2]. Available from: https://www.gov.uk/government/publications/childhood-obesity-a-plan-for-action

27. Department of Health and Social Care. Restricting promotions of products high in fat, sugar and salt by location and by price: government response to public consultatio [Internet]. 2019 [cited 2026 Apr 28]. Available from: https://www.gov.uk/government/consultations/restricting-promotions-of-food-and-drink-that-is-high-in-fat-sugar-and-salt/outcome/restricting-promotions-of-products-high-in-fat-sugar-and-salt-by-location-and-by-price-government-response-to-public-consultation

28. UK Government. Tackling obesity: empowering adults and children to live healthier lives - GOV.UK [Internet]. 2020 [cited 2023 Nov 23]. Available from: https://www.gov.uk/government/publications/tackling-obesity-government-strategy/tackling-obesity-empowering-adults-and-children-to-live-healthier-lives

29. Holmes H. The Grocer [Internet]. 2022 [cited 2026 Apr 28]. A timeline of HFSS restrictions: From nutrient profiling model to advertising clampdown. Available from: https://www.thegrocer.co.uk/analysis-and-features/a-timeline-of-hfss-restrictions-from-nutrient-profiling-model-to-advertising-clampdown/672275.article

30. Department of Health and Social Care. Healthy food revolution to tackle obesity epidemic [Internet]. 2025 Jun [cited 2026 Apr 28]. Available from: https://www.gov.uk/government/news/healthy-food-revolution-to-tackle-obesity-epidemic

31. NHS England. Fit for the Future: 10 Year Health Plan for England [Internet]. 2024 [cited 2026 May 3]. Available from: https://www.england.nhs.uk/long-term-plan/

32. Quinn I. The Grocer [Internet]. 2020 [cited 2026 Apr 28]. Tesco and Sainsbury’s pledge to ditch multibuys despite government u-turn. Available from: https://www.thegrocer.co.uk/news/tesco-and-sainsburys-pledge-to-ditch-multibuys-despite-government-u-turn/680469.article

33. Kantar. Kantar [Internet]. 2026 [cited 2026 Apr 28]. Grocery Market Share. Available from: https://www.kantar.com/uki/campaigns/grocery-market-share

34. Tesco PLC. Tesco PLC [Internet]. 2023 [cited 2025 Nov 16]. Tesco reaffirms commitment to support healthy, affordable diets. Available from: https://www.tescoplc.com/tesco-reaffirms-commitment-to-support-healthy-affordable-diets/

35. Eykelenboom M, Van Stralen MM, Olthof MR, Schoonmade LJ, Steenhuis IHM, Renders CM. Political and public acceptability of a sugar-sweetened beverages tax: a mixed-method systematic review and meta-analysis. Int J Behav Nutr Phys Act. 2019 Sep 4;16(1):78. doi:10.1186/S12966-019-0843-0 PubMed PMID: 31484538.

36. Kininmonth AR, Jenneson VL, Pontin F, Halford JCG, Johnstone AM, Morris MA, et al. Customer awareness and perceptions of the high in fat, sugar, and salt (HFSS) placement legislation and impacts on self-reported food purchasing. Food Policy. 2025 Aug 1;135:102941. doi:10.1016/J.FOODPOL.2025.102941

37. Dhuria P, Muir S, Lawrence W, Roe E, Crozier S, Cooper C, et al. Women Consumers’ Views on Legislation to Restrict Prominent Placement and Multibuy Promotions of High Fat, Sugar, and Salt Products in England: A Qualitative Perspective. Int J Health Policy Manag. 2023 Dec 1;12(Issue 1):1–9. doi:10.34172/IJHPM.2023.7597 PubMed PMID: 38618804.

38. Ofcom. Online Nation Report 2025. Ofcom [Internet]. 2025 Dec [cited 2026 Dec 2]. Available from: https://www.ofcom.org.uk/siteassets/resources/documents/research-and-data/online-research/online-nation/2025/online-nations-report-2025.pdf?v=409837&utm_source=chatgpt.com#page=35

39. SOC 2020 Volume 3: the National Statistics Socio-economic Classification (NS-SEC rebased on the SOC 2020) - Office for National Statistics [Internet]. [cited 2026 Sep 8]. Available from: https://www.ons.gov.uk/methodology/classificationsandstandards/standardoccupationalclassificationsoc/soc2020/soc2020volume3thenationalstatisticssocioeconomicclassificationnssecrebasedonthesoc2020

40. Malterud K, Siersma VD, Guassora AD. Sample Size in Qualitative Interview Studies: Guided by Information Power. Qual Health Res. 2016 Nov 1;26(13):1753–60. doi:10.1177/1049732315617444 PubMed PMID: 26613970.

41. Bowen GA., Atkinson Paul, Delamont Sara, Cernat Alexandru, Sakshaug JW., Williams RA. Sensitizing concepts. 2020.

42. Competition & Markets Authority. GOV.UK [Internet]. 2024 [cited 2026 Oct 13]. Loyalty Pricing: Research and analysis. Available from: https://www.gov.uk/government/publications/review-of-loyalty-pricing-in-the-groceries-sector/executive-summary

43. Kininmonth AR, Jenneson VL, Pontin F, Halford JCG, Johnstone AM, Morris MA, et al. Customer awareness and perceptions of the high in fat, sugar, and salt (HFSS) placement legislation and impacts on self-reported food purchasing. Food Policy. 2025 Aug 1;135:102941. doi:10.1016/J.FOODPOL.2025.102941

44. Rao M, Beltramo B, Sadler CR, Youssef Abboud K. Taking cognisance of women’s domestic foodwork in the debate on ultra-processed foods. Crit Public Health. 2026 Dec 31;36(1). doi:10.1080/09581596.2026.2664922

45. Ford A, Eadie D, Adams J, Adamson A, White M, Stead M. Parents’ and carers’ awareness and perceptions of UK supermarket policies on less healthy food at checkouts: A qualitative study. Appetite. 2020 Apr 1;147. doi:10.1016/j.appet.2019.104541 PubMed PMID: 31778731.

46. Papoulias S, Callard F. “A limpet on a ship”: Spatio-temporal dynamics of patient and public involvement in research. Health Expectations. 2021 Jun 1;24(3):810–8. doi:10.1111/HEX.13215 PubMed PMID: 33745192.

47. Statista Research Department. Statista [Internet]. 2026 [cited 2026 Oct 13]. UK: leading social networks by usage reach 2025. Available from: https://www.statista.com/statistics/284506/united-kingdom-social-network-penetration/

48. Fielding-Singh P, Oleschuk M. Unequal foodwork: Situating the sociology of feeding within diet and nutrition disparities. Sociol Compass. 2023 Apr 1;17(4):e13067. doi:10.1111/SOC4.13067;JOURNAL:JOURNAL:17519020;ISSUE:ISSUE:DOI

49. Food Foundation. Food Foundation [Internet]. 2026 [cited 2026 Oct 13]. Rising food insecurity levels lead to calls for “Good Food Bill” to protect citizens from next cost of living crisis. Available from: https://foodfoundation.org.uk/press-release/rising-food-insecurity-levels-lead-calls-good-food-bill-protect-citizens-next-cost

50. Bennett R, Zorbas C, Huse O, Peeters A, Cameron AJ, Sacks G, et al. Prevalence of healthy and unhealthy food and beverage price promotions and their potential influence on shopper purchasing behaviour: A systematic review of the literature. Obes Rev. 2020 Jan 1;21(1). doi:10.1111/OBR.12948 PubMed PMID: 31633289.

51. Kaur A, Lewis T, Lipkova V, Fernando S, Rayner M, Harrington RA, et al. A systematic review, and meta-analysis, examining the prevalence of price promotions on foods and whether they are more likely to be found on less-healthy foods. Public Health Nutr. 2020 Jun 1;23(8):1281–96. doi:10.1017/S1368980019004129 PubMed PMID: 32209142.

