## Supplementary File 1 for "Consumer perspectives and behaviours towards restrictions on volume-type price promotions on less healthy foods in England’s supermarkets: Inductive thematic analysis of one-to-one interviews"

### Interview Schedule: Public knowledge, attitudes, and behaviour towards bans on special offers (price promotions) on Hight Fat, Salt and Sugar (HFSS) foods in UK Supermarkets

#### PRE-AMBLE AND INTRODUCTION, OCCUPATION OF PARTICIPANT CONFIRMED

- Participants asked to confirm their identity (ask for their name and email address if applicable).
- Purpose of interviews confirmed.
- Consent form
- Start recording

#### P.1 PARTICIPANT SHOPPING HABITS

**Lead question: Tell me a little bit about the supermarket food shopping that you do.**

*Other prompt questions if not covered in the conversation following from above*

- Where do you typically do your shopping?
- Which supermarkets do you shop from?
- How often do you shop for food at a supermarket?
- Which supermarkets do you shop from?
- Do you plan ahead what you will buy or decide as you go?
- Who do you shop for?
- How would you describe your current household budget for food shopping? How challenging is it to manage this budget throughout the week, if at all?
- What is important to you when you are deciding what to buy? I.e. taste, price, health?
- Do you do any online shopping?

#### P.2 ENGAGEMENT WITH HFSS PROMOTIONS

*Today we’re talking about special offers, such as Buy One Get One Free, or 2 for 1s, that are used to sell certain foods in supermarkets. (Show visual prompt)*

**Lead question(s): What do you think of special offers like these? What do you do when you come across special offers in the supermarket?**

*Other prompt questions if not covered in the conversation following from above*

- Can you remember the last time you saw a special offer in a supermarket? Can you tell me about it; where, when, what product was the special offer for? What did you do when you saw the special offer? Would you say that’s typical? If not, what would be?
- Do you have a strategy for what to do when you come across special offers like these? Do you tend to stick to your strategy when it comes to shopping?
- How do you feel when you see special offers on these kinds of foods; does it feel like a good deal, a treat, or does it cause any mixed feelings?
- Do you ever buy these foods on offer when you hadn’t planned to?
- Do you feel that special offers help you stick to your food budget, or do they sometimes make it harder?
- Do you think price promotions make it harder or easier for you to make healthy choices? Why?
- Are there times when you feel you must choose between price and buying what you feel is healthier?

### Interview Schedule: Public knowledge, attitudes, and behaviour towards bans on special offers (price promotions) on Hight Fat, Salt and Sugar (HFSS) foods in UK Supermarkets

#### P.3 ENGAGEMENT WITH BANS ON HFSS PROMOTIONS

Part a:

**Lead question(s) Have you noticed a change recently regarding these kinds of special offers?* What do you think of these bans on special offers?**

*If no, explain that: *Since October 2025, the UK government has banned UK supermarkets from using special offers on certain high fat, salt and sugar foods. These bans were implemented as part the Government’s strategy to encourage healthier food purchases instore. They are seen by the government and by health campaigners as a way to make society fairer, because they help ensure that people shop for healthy food when they’re out in the supermarket. However, in the past, the Government has delayed implementing these bans because some people have said they might make shopping more expensive.*

*Other prompt questions if not covered in the conversation following from above*

- Do you think the bans could be helpful or unhelpful to you?
- Do you think these bans are fair or unfair, make no difference?
- Would a ban / have these bans affected what you buy at all? If yes, how?
- Do you think that restricting special offers is a good way to encourage healthier eating, or not? Why?
- Do you think that restricting special offers will have an impact on you financially? If so, what do you think the impact would be?

Part b:

*Before the government introduced these bans, Tesco and Sainsburys voluntarily decided to stop doing special offers on unhealthy foods.*

- What do you think of these decisions? Does this change what you think of Tesco or Sainsburys? How/why?
- Do you think there are other ways supermarkets and/or governments could help people make healthier choices? Such as product placement, better pricing on healthy foods, clearer information.

#### WRAPPING UP

- Important points identified throughout interview reframed, and accuracy confirmed.
- Participant asked if there were any other points they would like to make or if there is anything that they think hasn’t been asked but should have been.
- Participant asked if they know anyone else who might be interested in taking part and whose opinion they think may differ to their own, or who is from a different demographic background.
- Participant asked if they would like to be sent a summary of our research findings once they are available.
- Participant thanked for their time.

***Additional prompts to be used throughout and where appropriate:**

***“why?”, “why not?”, “what do you mean by that?”, “in what way?”, “can you tell me more about that?”, “how come?”, “how common do you think that opinion is?”***

### Interview Schedule: Public knowledge, attitudes, and behaviour towards bans on special offers (price promotions) on Hight Fat, Salt and Sugar (HFSS) foods in UK Supermarkets

#### Visual prompts

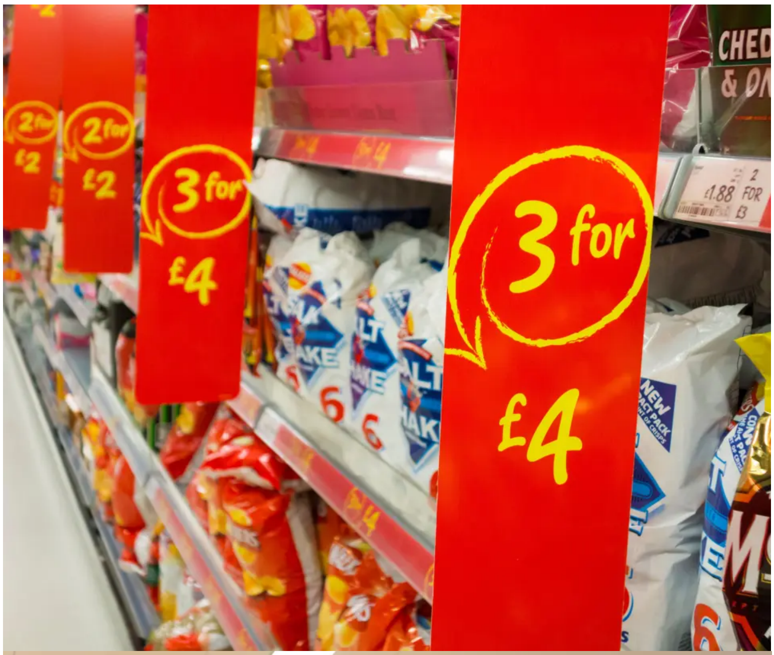


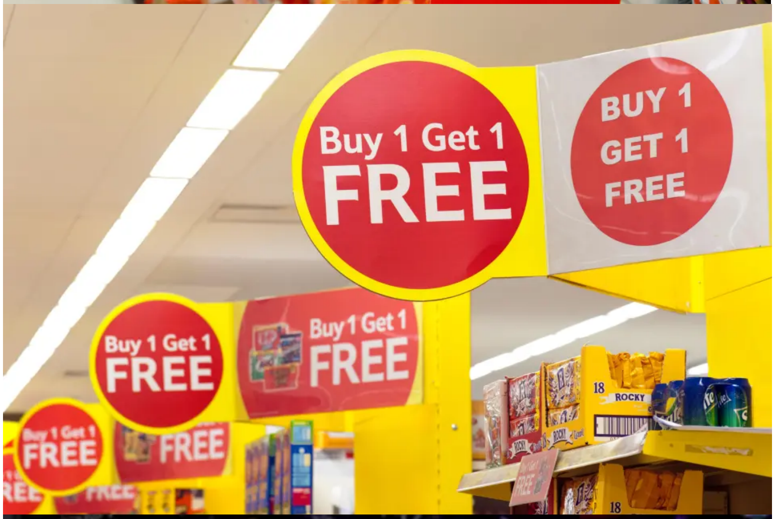


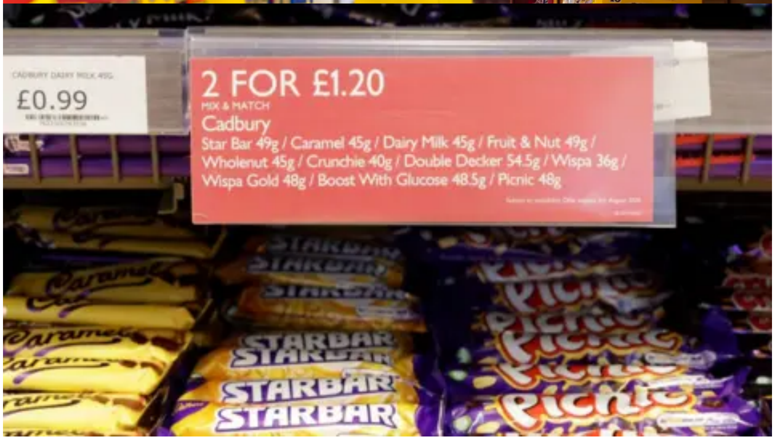
