## Supplementary File 2 for "Consumer perspectives and behaviours towards restrictions on volume-type price promotions on less healthy foods in England’s supermarkets: Inductive thematic analysis of one-to-one interviews"

### Quotation Catalogue: Themes, codes and exemplar quotes

#### Theme one: Shopping during a cost-of-living crisis

| Code included in this theme | Example quotation(s) |
| --- | --- |
| Budgeting | Lois: I do a shop, like, every three weeks or not weekly. Not a frequent shop. I don’t have, like, a weekly budget, but rather I try to look for the best deals and try to keep prices to a minimum but order enough food for me. So, I’m always ordering, like, the cheapest supermarket brand of everything. So, I don’t necessarily have a fixed number in mind that I have to keep to. It’s more just trying to get all the best deals, but, like, order enough food that will last me and then I pay for that by working alongside. |
| Buying fewer HFSS products | Maria: The cost of food price has definitely changed the way I shop. NE Yeah, yeah, absolutely. Maria: I don't just buy things just because I think, oh yeah, they look nice. I don't do that anymore. I used to, I don't do that anymore. |
| Can’t afford to waste anything | Helen: our budget is quite, well what’s the word [pause], we don’t waste money if that makes sense and if something’s really cheap we will just stock up and it wouldn’t be a problem to just spend let’s say £100, you know, buying loads of things that we know is a good price and that we’re going to use throughout the next few months. |
| Mental health | Lois: Obviously, the money adds up and even one item that you would’ve got free, that will add up to loads of money and if you have less food, then it’s just… I feel like it then leads to mental health issues because with finance and hardship, that’s a really… Like, even just trying to be conscious financially about food, I feel like having that deal taken away, that really adds to mental health strain and stress. And I think wellbeing. It just damages wellbeing. |
| Rationing at end of the month | Ruth: Oh, yeah, yeah, very much so. I think towards the end of the month, when the money’s like a little bit, I’m like, then my mind is like, okay, you have to ration out. Because when you have a lot of money, you can always say, “Oh, I’ll just, I can buy this and it will like, last for later”. But like, when you have limited amount of money, then you’re kind of forced to actually stick to it. So yeah, I would say sometimes I’ll be like, okay, that’s for next month, kind of thing. I don’t think I can afford this this month. |
| Shopping less often | Maria: The cost of food price has definitely changed the way I shop. NE Yeah, yeah, absolutely. ID3 I don't just buy things just because I think, oh yeah, they look nice. I don't do that anymore. I used to, I don't do that anymore. |
| Wealthy but still impacted | James: I mean, being on a pension, they say it earns as well, but money’s not the way it used to be where I used to shop in Waitrose because I could afford it, but I’ve cut back on that now. So, yeah, I have a budget that I stick to. |
| Fresh produce not affordable | Kelly: Trying to eat healthily, whether that’s affording to or just in general, what’s it like for you? That kind of experience, like, how easy or challenging would you describe it to me, in the context of the life that you’re living in? ID30: It’s pretty |

| | |
| --- | --- |
| | challenging in that a lot of healthier snacks and such, like… I would love to eat fruit that’s like, you know, fresh fruit and veg but fruit in particular is getting more and more expensive, doesn’t last very long.<br><br>Lina: I love blueberries. I don’t buy blueberries because the price of blueberries is just ridiculous. Any fruits which are not apples or bananas I have been out of my sort of rates… Sorry, price range. So I don’t buy them, even though I like them I don’t buy them. So yeah. |
| Healthy eating is for financially stable people | Anne: I was a student and right now I’m still looking for a job, so I think the price is most important. But I think, I can tell like if you’re already financially stable in the UK I think you can be to more healthier, like the healthier options and maybe like better quality foods, I think, if you have more budget. |
| HFSS products are a luxury | Dom: I try and be a bit frugal most of the time and then when I see a good deal or maybe something a bit more premium, I would spend more than I would have wanted to on that specific thing to get maybe an extra thing that's more premium, or if it's something that is like maybe a luxury, my specific one would be like dark chocolate, then I would buy more than I wanted to, to have the sensation of having a bargain on something that I like, that I think I can …, that I think is a good deal |
| Only shopping from the clearance section | Anne: When you are doing your food shopping do you have like a budget that you are trying to keep to right now? ID7: Not really but most likely because I like to do the shopping usually at night, like in the evening because I know like some of the reduced products usually are later, at the end, so I… And I usually choose from the clearance section where there is like a sticker on all of them. So I think like most of the products from there like always suit my budget. [Laughs] So I don’t really have but usually always on offer |
| Unemployment | Robert: I’m not working at the moment. I’m sort of on long-term sick, and as a result I’m claiming universal credit and PIP which obviously means limited income as you’d imagine. So, that means I’m in the house quite a lot which impacts obviously what I spend on shopping and food, that kind of thing. |
| Vegetarianism to save money | Lina: I’m trying not to go more than maybe £40 per week. I would say that is my budget. I usually do that because I’m vegetarian as well so we don’t buy meat, so it does help quite a lot. |

**Theme two: The loss of a valuable tool**

| Code | Example quote |
| --- | --- |
| Against the restrictions – Makes shopping more expensive | Steph: I think it’s a ridiculous idea only because, like I say, I use it to stockpile. NE: Yeah. Steph: And it does help give you the relief because everybody knows everything is becoming so much more expensive and you just have to do what you have to do.<br><br>Helen: I would say it was more, just to save money. To save us from having to go to the shop multiple times because that’s also time, effort, you know, if you’re driving to a shop that’s also fuel that you’re wasting to go for lots of little shops. So I would say no it wasn’t making us eat more. |
| Against the restrictions – Likes to stockpile | Ayesha: I just stack it in because I have a snack cupboard. So I like to have movie nights and things like that with my siblings. So it’d be like saving money as well, wouldn’t it, because if you have a two for one deal or buy one get one free, and I’d stack it in my cupboard, in the snack cupboard, so yeah.<br><br>Ruth: I would just buy like a lot because it works out cheaper. |
| Chronic illness | Kelly: I’m neurodivergent, so it’s very inconsistent obviously from even like, berry to berry, for example, in the same pack. And with the other stuff, when it comes to things like vegetables and meals and such, they take more prep which I struggle to do. The pre-prepared ones, some of them they either don’t last more than like, a day, and I can forget about them in that time. Low on freezer space already… A lot of it is time and physical energy, to be able to prepare to those things. I can’t just like, reach for them, they’re harder to just do something like chuck in the air fryer, things like that. |
| Getting a deal is fun | Josh: So there’s actually something potentially beneficial about those offers, then? Now that you know that they’re gone, how does that feel to you that you won’t be able to take advantage of this sort of offer anymore? Josh: I mean, it is a little bit devastating to be fair. I feel like ‘devastating’ is an extreme word. But I mean, it’s a good offer, buy one get one free and things like that, they’re good offers. So it’s a shame but it’s definitely, to be honest, I’m less likely to want to buy those sorts of things now, like sugary, fatty foods, because I try to eat healthy where I can anyway. So if I didn’t see deals for those things I’d be like, oh, I might as well save my money and not buy them and then I’ll be healthier as well.<br><br>Ruth: I thought it’s a good thing, because it’s positive for me. It’s cheaper. Anything that… And people love cheaper things, so I don’t think it impacts me in any way. And I get food, good food. |

| | |
| --- | --- |
| HFSS suits neurodivergent overstimulation | Kelly: I’m neurodivergent, so it’s very inconsistent obviously from even like, berry to berry, for example, in the same pack. And with the other stuff, when it comes to things like vegetables and meals and such, they take more prep which I struggle to do. The pre-prepared ones, some of them they either don’t last more than like, a day, and I can forget about them in that time. Low on freezer space already… A lot of it is time and physical energy, to be able to prepare to those things. I can’t just like, reach for them, they’re harder to just do something like chuck in the air fryer, things like that. |
| Hosting guests | Lina: Stocking, you know if someone was invited, like say there is some Belgian chocolate. Everyone likes Belgian chocolate but it’s really expensive when you’re buying Belgian chocolate just to have it. So if I see some discounts which are the like, well quite big, quite substantial, I’m just going to grab it, you know. |
| Used VPPs before the restrictions | Mariam: Yeah, I had like, the yoghurt snacks, and all these like, Yoyo Bear snacks and a lot of them. I remember like, being younger, I’m pretty sure that they did have offers on these sort of snacks. But now when you see them, they’re a lot more expensive. |
| Uses VPPs to try new things | Dom: My housemates sometimes get like pre-made sauces for pasta, which are kind of on a deal all the time. It does make sense. So, you sort of go around trying them all, like two-for-one. I know I get two of a different one this week or try some more. And that's sort of …, the deal is you get to try a variety or are enticed to try different ones, which is also a nice thing. When you know you like pasta and sauce, having the driver to try a different thing because it's free or seemingly like a deal, that also comes up quite a lot in the shopping. |
| VPPs used to buy gifts | Michael: if I go back to [Asian country], sometimes I buy the chocolates. If I’m in that season, I might be realise why they are no longer one or one. One plus one. Because when I going back to [Asian country], I could buy one plus one promotion. |
| Uses VPPs to stockpile for more difficult times | Aya: Obviously as a working-class household, my parents would try and save up money as much as they can. Growing up, my mum would just hid away some snacks from us so we didn’t eat them all at once basically and just enjoy them more when we actually wanted it, or just to regulate consumption on this junk food. And obviously we couldn’t afford too much of it as well and when we moved here, that was the same thing. |
| Children’s packed lunches | Mariam: specially families that have smaller children, and in terms of school snacks… Because that was a big thing when I was growing up as well. Obviously, finding snacks that are much cheaper than the ones that they already offer. So I guess it could take it away from certain parents that really can’t afford the more expensive ones. And… It’s not necessarily like, that obviously the more expensive ones would be of higher quality, but most of the time that tend that they are. I’d [?? 14:02] that they are. So I guess that could impact them negatively, in terms of them having to sacrifice and what they’re choosing, or where they’re choosing to shop or the products that they buy. |

| | |
| --- | --- |
| | Dom: my mum was also unemployed when we were growing up and I think she did stock up on things that you would have for kids’ lunch boxes, for example, which sometimes are like fine fat, sugar, salt. I don't know what kids eat these days, but it's definitely, probably in my day, sandwiches, a pack of crisps and a fruit. And that pack of crisps gets expensive. And they last forever. I don't know what else is, but I like yoghurts sometimes, little kids' yoghurts, treats, things that you would give to kids. I remember that I …, she probably hid some like Bournville, Cadbury's Bournville around. So that when I was like, “please!”, I did get …, there was one to be had, like for birthdays, like boxes or you know, those little Lindt balls<br><br>Judith: I was a single parent for a few years when my kids were small and having to do four packed lunches, I was always looking out for what was on offer that I could put in lunches for school and that probably would have been biscuits like Clubs, Penguins, that sort of biscuit just to fill up lunch boxes really because it was cheaper to buy that kind of thing because it was never anything healthy that was on offer. You never get fruit on buy one get one free. |

#### Theme three: Promotions are a challenging force to resist

##### Part 1: Acknowledgement that promotions are a force pushing individuals towards food choices that they don’t want to make

| Code | Example quote |
| --- | --- |
| Annoyance caused by VPPs | Josh: Well, how do you feel about that dynamic that you sometimes leave with things that you didn’t plan? Josh: It can be frustrating when I get back and I eat and then I’m like, why have I spent all this money on food that I didn’t want? Essentially I was just hungry and it was a quick fix. But now that I’ve actually eaten, if I was to go and do that shop again, I’d buy actual healthy food. NE: Right, okay, I see what you’re saying. So it’s not like it’s a great situation or something that you particularly like necessarily? Josh: Oh, it’s very frustrating, it’s very frustrating.<br><br>Deanna: I do have a sweet tooth which is another one of the reasons why I do my bulk shop online because I just don’t order it. If I’m going round the shop, I will pick them up. And I remember on numerous occasions buying kind of buy one get one free and eating them in one session and just feeling really shitty about myself. |
| Restrictions have reduced consumption | Chloe: I’ve noticed that obviously I don’t buy crisps as much. Obviously they’re quite unhealthy and two, obviously if there’s no incentive to like buy another packet for cheaper or like yeah just for cheaper, I won’t buy it.<br><br>Dom: I know it’s since you told me that that deal ban had gone into effect, I've eaten an alarmingly reduced amount of chocolate. |

| | |
| --- | --- |
| | Luke: Yeah, okay. And so do you, I know you said that you don’t normally use these offers a lot, but do you feel like this policy’s affected you in any important way to you? Luke: I mean, somewhat. Because obviously this came into place while I was in secondary and like, I’d go to the shop before college, no, before high school, and see what snacks they’ve got. Like it used to be, buy two get one, but now it’s more like you have to wait ‘til summat’s going to go out of date, or it won’t really be on sale. NE: Yeah, yeah, I see what you’re saying. And does that change kind of bother you? Does it feel like there’s something that you’ve kind of lost out on from that? Luke: I feel like, me back then, yeah, I’d say. It’s quite unfortunate I can’t get more for what I pay. Me now, not too bothered. It’s probably for the better. |
| Restrictions make them shop more mindfully | Kelly: it kind of like, makes me think a little more mindfully about how often we buy those things, and kind of just like, making it last. So we would still buy those types of foods, but we would maybe do it a little less often because it costs more, if that makes sense. And then wanting to explore other options that might be better, that kind of last longer, and also, we like them. |
| Restrictions support – Covers covertly unhealthy food | Deanna: it was always on things like biscuits, sort of the more unhealthy stuff. But even yoghurts, when they used to do the buy one get one free, they were the sugar-loaded yoghurts. |
| Restrictions support – Good for society | Ayesha: I feel like of course I think you could say it’s good, because of course I feel like in the UK of course when the government started sugar taxing and stuff like that, I thought that was pretty good because of course they want to tackle obesity and stuff like that. |
| Restrictions support – Want to be discouraged | Josh: I try and set a rough budget in my head. I don’t set myself to a strict budget to the point where I’ll put something back if I’ve gone £2 over or something, but I try and say to myself, I’m going to spend £55 on this shop and if I’m a little bit over that’s alright, but I’m going to try and keep it to about that price. But I’m not very good with budgeting in general because I have [mental health disorder]. So when I’m in the shop sometimes if I’m trying to follow a list or a budget, no matter whether I’ve made a list, no matter if I’ve eaten before, I will end up leaving with some rubbish anyway. It just decreases the amount of rubbish I end up buying. |

| | |
|---|---|
| Restrictions support – Helps resist temptation | Harriet: I’d probably be glad, because it takes away that temptation. Because I don’t want to eat that much sugar, I am like trying to stop eating as much sugar. But I would be, I would be quite relieved, because it just makes it that much easier to not eat so much sugar, for me. But yeah. |
| Restrictions support – Saves money | Harriet: Oh, yeah, that would be good if that ban came into place, definitely. I would save a lot of money. [laughs] Because you don’t think about it, when you just go to the shop and you pick up like, a couple of things. You’re like, “Oh, it’s only a few pounds”, but it really adds up. And then I look at my bank statement at the end of the week, I’m like, “Where did that go?” [laughs] |
| VPPs are a trap | Mariam: I think when it comes to my parents, my dad would definitely sort of interact with these kinds of deals. Maybe because he’s like the one that you know, controls the budget. So it’s like a free for all for him, I know that. [laughs] But for my mum, she most sticks to the budget. And if it’s not a necessity, then she wouldn’t really get it. And she’d always encourage me and my younger sister, you know, “When you’re out, don’t fall for these sort of deals. You need to take care of yourself”. So she sees it [the restrictions] as more of a positive sort of thing. |
| VPPs cause food waste | Michael: Sometimes I throw it away, because I couldn’t finish on time. So I think that promotion makes me spend more money, because when I saw the price, even if the price is little bit expensive, but if they give me two, I calculate myself. And then per unit, probably two BOGO promotion wins cheaper. But at the end, I spend… My money is wasted, because I have to throw away, because it’s out of date. So for single person, the promotion makes me why, but at the end is not expected. |
| VPPs encourage impulse buying | Hannah: So it tended to be, it used to be like if I was nipping into the convenience kind of, you know, Tesco Express kind of situation. Now that I do my shopping every few days at the Coop or the Marks & Spencer’s I would say yeah it kind of fits into my impulses, unhealthy kind of mindset. Yeah it’s definitely kind of like a, it’s not necessarily, it’s hardly ever something that would’ve been on my list, it’s usually taking advantage of the offer because I see it. The promotion works [laughs]. |
| VPPs encourage scarcity buying | Dom: the only way I sort of interact with it as a regular, like something that I notice while I'm shopping, is when I go to get Lindt dark chocolate and it sometimes is like two-for-one, or three-for-two, or Tony's Chocolonely, and then I will get it when I see it's on offer, even if I didn't go to the shop for it, because I know that that is like an ephemeral bargain, even though it may not be. I have been burnt before. I'm like, I don't need it this time, I'll get it next time, and it's gone, and it's at full price. |

| | |
| --- | --- |
| VPPs encourage spending | Harriet: If it’s a really good deal and then, I don’t know, the lizard part of my brain is like, oh, I’m never going to get that again, I need to get it. Then yeah, I do sometimes. [laughs] |
| Voluntary restrictions – Ambivalence | Ruth: I think that’s good, I think that’s good. But I’m like, it doesn’t really change my opinion of them. Like, I think they’re just okay supermarkets, so yeah. |
| Voluntary Restrictions – Positive reaction | Anne: Yeah, I have never seen the buy one get one free in Tesco and Sainsbury’s, so maybe it’s a good path I think. |

**Part 2: There are some who are able to resist volume-type price promotions on HFSS foods**

| Code | Example quote |
| --- | --- |
| Anti-proportionate eating notion | Lois: I feel like personally it doesn’t… I don’t see myself nor anyone eating both. I feel like you would just eat one. NE: Yeah. Lois: And I don’t even think I’ve ever just eaten both in, like, one sitting, you know? |
| VPPs less appealing when I have more money | Robert: It would depend, I guess, on how much money I had available to me. So, like, I mentioned before, the time of the month when I had either a lot of money at the beginning of the month when I’ve just been paid versus the end of the month. So, maybe at the beginning when I was feeling a bit flush and it was, like, an offer to, say, spend so much and get the third one free or whatever it was, I wouldn’t be as tempted because I didn’t need? to make the extra savings. So, it wouldn’t be as important to me because I would feel like, well, I’ve already got enough money anyway. So, why would I need to make a saving? |
| Asian cultural influence | Lorna: Since I cook from the scratch, so not used to buy a meal deal or prefer ready meal foods. But my grocery list definitely I need to have chicken, for example, eggs. Veggie is very quite variable, but mostly I always stock like, spinach, spring onions, carrots and then others ingredients like essentials, [?? 07:27] seasoning. Fruits, mostly I always buy the apple and banana. And orange, that’s the regular items. Cheese is… What else? Oil of course, sometime I coconut milk because I’m Asian, so is quite a lot of coconut mil I need use in my meals. Yeah, pretty much it’s more like I trying to balance my meal, my ingredients. I mean I’m not only meat lover, but also I need to have some veggie and fruits that can consumes for my household. |

| | |
| --- | --- |
| Naturally easy to avoid VPPs | Hannah: I’m buying what I want anyway. I might not usually buy crisps though, do you know what I mean, I might… that’s not on my list ever. So I’d only ever really, probably even halt in the aisle if there was an offer that caught my eye. So to that extent those offers are definitely selling me something that isn’t on my list. Then equally I’m not, you know, I’m not addicted to the offers I can quite easily sail by without buying them as well. So they speak to my impulses, but yeah it’s not like an addictive thing so.<br><br>Noah: No, no. I don’t think that’s one that’s really played on my mind. I’m not someone who has an extremely sweet tooth. I don’t know, teeth start to hurt with too much sugar kind of vibe. No, I can’t think, even I don’t know, maybe because it was just in Ireland for so long that I never saw that. I just can’t remember seeing three for two offers when it comes to confectionery or crisps.<br><br>James: Yes, it’s a policy I like. I like the policy, I would encourage it, because I know we’ve got a problem of food poverty with a lot of families and a lot of kids are in food poverty, but then those families that can afford it, then I fear that they are tempted to buy the wrong types of food. And you know? I had a McDonald’s once in 1976 and I’ve never eaten one since then. I don’t understand this fascination with all this fast food and I think, well, you don’t know what’s in it. You don’t know how it’s been prepared, you don’t know… You know, I’ve seen the McDonald’s adverts. For example, saying, “Oh, it’s all British beef.” Then I think, yeah, but what’s in the sauces that you put on? What’s in the bread? And I feel that people just get dragged in because supermarkets make it easy for them. So, that’s why I support this policy. |
| Single people less impacted | Michael: One thing come in my mind, I don’t know if helpful or not. But because I’m just single person, single family. So I think it depends on what family… How many family members do you have. So if I have like, just, mother father and [?? 13:28 street kid], let’s say that. But and if that promotion no longer available, it might be impact my grocery shopping. But as a single, that’s why I didn’t realise even that law is started. But I might be, I’m possibly realise if I have a child or other family member. NE: Mm, I see what you’re saying, where there are more people in the family. |

**Part 3: Strategies used by those who resist VPPs**

| Code | Example quote |
| --- | --- |
| Strategy – Ask oneself if the food is healthy | Harriet: If it’s something I know I’ll, like yeah, with Oreos or like a can of Coke or something. If it’s something I know I’m going to like, consume multiple of, then I’ll buy it. But if it’s like, buy two for [?? 07:40] instead of one, I generally won’t buy two of them, because even though it’s better value, I don’t actually need two of them. So I end up paying more anyway, if |

| | |
| --- | --- |
| | that makes sense. Things like biscuits, Oreos, or crisps as well. Definitely tends to be sort of, I’ve got a bit of a sweet tooth. [laughs] |
| Strategy – Ask would I buy this anyway | Judith: only if it’s something that we would definitely use or I could, if it’s a really good offer and I can, say, batch cook something with it and put it in the freezer, I would buy it then. |
| Strategy – Compare first, buy later | Anne: I think it depends on how good the saving is. Like if it’s a buy one get one, if there are already some products, some similar products within different range, sometimes it’s basically that product is already expensive. And then buy one get one, with the buy one get one the price after the reduction is still the same with the lower end products, like the budget product or maybe like the product from the store itself with the brand from the store. Sometimes I also compare because yeah, many of the big companies they already have a higher, higher prices rather than the local supermarket. I usually compare first and then decide later. |
| Strategy – Mother’s warning | Mariam: Yeah, I think when it comes to my parents, my dad would definitely sort of interact with these kinds of deals. Maybe because he’s like the one that you know, controls the budget. So it’s like a free for all for him, I know that. [laughs] But for my mum, she most sticks to the budget. And if it’s not a necessity, then she wouldn’t really get it. And she’d always encourage me and my younger sister, you know, “When you’re out, don’t fall for these sort of deals. You need to take care of yourself”. So she sees it as more of a positive sort of thing. |
| Strategy – Online shopping | Carys: Online a lot less browsing. We have a running list between us, a Google Keep list on our phones where we add things that we're running out of, and I have a Google Keep note of meal plans, so I kind of know the very basic ingredients of what …, if we want to cook particular …, it’s very simple meals, I know what ingredients to add. And I usually have a quick glance at the fridge and the cupboard just to remind myself of the stuff we're running out of, so not a lot of browsing online. Also, I don't really like browsing online, but in the shops, it's a bit different.<br>Hannah: I used to do quite a lot of, well most of my shopping through delivery, through an app. I would usually not take advantage of BOGOF offers when I was shopping in that way. I was kind of more, I was less likely to be impulsive when I was shopping for delivery. |
| Strategy – Stop and think | Luke: Me personally, obviously, like my main three things is, do I actually want it? Like, would I buy it if it wasn’t on sale? Then how big of a sale is it? Like, if it’s like 80% off or summat, and I’m like, a bit iffy on if I want it, I’ll get one or two. Then it’s just like, how good is it for me? Because I’m not going to be buying an obscene amount of unhealthy stuff to eat. |
| Undoing childhood | Jonny: I think I’m someone who eats quite healthily, but I still have a massive sweet tooth and I think I’ve still actually worked backwards quite a lot from… Because of like, we haven’t had much choice in the culture we’ve grown up in about the kind of food that is just in our faces and brightly packaged so even for someone like me, who as I say I think I’m quite |

| | |
|---|---|
| | healthy and inclined to eat quite healthily and I can cook. It’s really easy if you’re just [?? 36:16] to be something super easy and highly… Wait, what’s the word? Why am I blanking? What’s the word like highly, not highly manufactured? What… |
| Planning a list | Alex: I plan quite a lot. I have a list otherwise I find the supermarket quite an overwhelming experience. And I have, I meal prep, so I have specific things that I’m going in knowing that I’m going to meal prep these across the week and the specific ingredients I need for those recipes. And that has been developed over a while and is probably the most locked down it has been because that’s how I used to shop, but now I’m going in with a very specific list that I know about how much it costs.<br><br>James: I know what I want, and I buy things that aren’t on the list, but I’m quite a careful shopper, I think. A savvy shopper. |

**Part 4: Some people find it much harder to resist VPPs – these are the people who want help**

| Code | Example quote |
|---|---|
| Aging | Mariam: It feels more like a positive, because now I’m actually looking at my wallet and thinking, oh, well I don’t really need that, it’s an extra cost. In terms of my health as well, I’m getting older so it’s time to actually start looking after myself.<br><br>Jim: I’m [sixties] next month, my wife is [sixties] in summer and we’re aware of the fact that the only things we can do to stay healthy are keep moving and eat well, you know, physical health. So, it’s half of our existence, in a way, half of our survival is based on what we’re going to eat, and I don’t go the point of everything’s organic, and it’s got to be from small producers. I would love it to be organic but I do know things that claim to be healthy and aren’t, you know, there’s lots of these bars and protein bars that, when you look, they’re really not healthy. So, I would say I’m in… I don’t know what percentage of people who think about healthy foods |
| Being working class makes it harder to eat well | Jim: You know, if they said that, “We can make this and it’s only going to be that amount of money, it’s very cheap,” then people will buy it. I mean, if you did two-for-one on alcohol, people would be drunk all over the place, I’m sure, because that’s the nature of an addiction to sugar or alcohol or anything, isn’t it, or if you’re on a low income. I do think that, if you’re on a low income, you’re forced into a certain way of doing it. I realise we’re quite privileged. We don’t have a huge income but we have the luxury of time and a little bit of wisdom because we’re older but yeah, I believe it’s all socially affected, on your income and your poverty, and, I mean, I was quite pleased when they repealed the cap on the two parent thing because I know that that’s where the problem is. You know, if you’ve got kids and you’ve got no money, and really, I |

| | |
|---|---|
| | don’t want to be like one of those people who says, “Oh, you should do this,” or, “You should do that,” but it really would help if you could bring them up in a certain way but yeah, so it’s politics, to me, it’s all politics. I’m a person who sees politics in everything, and there is, and this is one area that I see politics in. |
| Shopping led by craving and impulse | Josh: I try to make a list sometimes. It doesn’t always go to plan because I will just leave the shop with a bunch of rubbish if I don’t make a plan. So I’d probably say effectively make a plan about half the time then half the time I end up wandering round, going round. NE: And you said you leave with ‘a bunch…’, what do you mean by ‘a bunch of rubbish’? What kind of things is that for you? Josh: Especially if I’m hungry, I’ll leave with a lot of snacks, a lot of sugary foods, a lot of crisps, things like that whereas if I’ve planned in advance I’m more likely to buy ingredients, vegetables, fruit, things I can make into healthy, balanced meals.<br><br>Amir: If I do online shopping, I might like stick with the list. It’s really dangerous for me if I go by myself, like if I be there with my own, doing like face-to-face shopping, so I always like… When you see some promotions or you see something that, “Oh, I haven’t tasted for some, quite some time,” and then you kind of like put it in your basket and then you just realise, oh I’ll spend overboard, more than £50 per week so, yeah. |
| Chronic illness | Robert: Yeah, personally… Again, I’m not sure if it is the ADHD or what, but I’m very, very impulsive and I tend to overspend and, like, it’s always famine or feast with me. So, whenever I get an income, like, my money comes in, my universal credit, and my PIP, I find the first week, I have a lot of nice things, and then towards the end of the month when I haven’t got as much money, I have next to nothing and I’m literally ringing my mum up saying, “Mum, can I borrow 50 quid because I’m skint.” And it’s always the same conversation. “[M], you should’ve budgeted better.” And it’s the same every single month. I’m 44 years old, and I can’t budget properly and she always says the same thing. It’s “[M], you’re an intelligent man, you’re educated, but you budget like a five-year-old.” Same conversation every month, and I should know better, and I do know better, but it’s almost like not a literal wealth of riches because I haven’t got that much money, but my eyes just, like, glisten, glaze over and like, oh, I can buy this, and this, and this, and this. And I can get the cat this, and this, and this, and I overspend whenever I get money. So, I’ve always been the same. Everything I do is excessive and then I always struggle later on because I haven’t got the money to buy the basics after that. |
| Change of diet leaving home | Chloe: I can tell like ever since like obviously my mum, she cooks for me all time. Like since I started, like I don’t even cook for myself, I kind of like I mostly eat snacks ever since I’ve come to uni, only because of how accessible, how easy to eat they are so I pretty… Yeah. NE: Okay and like does that, do you mind that change? Is it… Chloe: I might. I’ve gained a significant amount of weight from that so I do think… |

| | |
| --- | --- |
| Children and impulse | Harriet: I’m just saying I think… ’m thinking it would probably, this [?? 15:31] restriction would probably be like, a lot more beneficial for maybe like, parents with their children as well. Because children that are with their parents, they’re sort like at a height with a lot of the snacks, and are probably like nag their parents like, “Oh, can I get this?” And then that can kind of invite more sort of, impulsive buying perhaps. Or [?? 15:55] I suppose really, as well, if you kind of go in without a plan. Like as you said earlier. But mm.<br><br>Carys: if my children are allowed some crisps for a treat and if I see two, you know, for the price of one, I'd be much more inclined because it saves me going back and buying it twice, even though I know probably we're more likely to eat everything before we even would have, in theory, gone back to buy the second, does that makes sense? It's never as good a deal as you think that we do. I'm definitely one to notice and think it's good value ... |
| Appreciate the restrictions due to mental health or illness | Josh: So I try and set a rough budget in my head. I don’t set myself to a strict budget to the point where I’ll put something back if I’ve gone £2 over or something, but I try and say to myself, I’m going to spend £55 on this shop and if I’m a little bit over that’s alright, but I’m going to try and keep it to about that price. But I’m not very good with budgeting in general because I have [mental health disorder]. So when I’m in the shop sometimes if I’m trying to follow a list or a budget, no matter whether I’ve made a list, no matter if I’ve eaten before, I will end up leaving with some rubbish anyway. It just decreases the amount of rubbish I end up buying.<br><br>Arran: I would just say that I think for me, I would prefer healthier food because I have diabetes so I always prefer for healthier food, even though the other food which is not healthy is more tempting and more tasty, but I think I would like to have more offers on healthier food than crisps or chocolates. |
| Limited time makes healthy eating harder | Alex: I was in catered college last year and when I came out of catered college even though I lived on my own before I just really wasn’t eating very consistently. And that is both not eating very consistently good food and also not eating consistently at all because if things are going to take a long time and I don’t know what I’m making, I’m a very busy person, I don’t have time to do that. So that is more of a concerted effort I’ve made towards the end of last term and all of this one, not to do that. |
| Motherhood | Dom: my mum was also unemployed when we were growing up and I think she did stock up on things that you would have for kids’ lunch boxes, for example, which sometimes are like fine fat, sugar, salt. I don't know what kids eat these days, but it's definitely, probably in my day, sandwiches, a pack of crisps and a fruit. And that pack of crisps gets expensive. And they last forever. I don't know what else is, but I [?? 10:14], like yoghurts sometimes, little kids' yoghurts, treats, things that you would give to kids. I remember that I ..., she probably hid some like Bournville, Cadbury's Bournville around. So that |

| | |
| --- | --- |
| | when I was like, “please!”, I did get …, there was one to be had, like for birthdays, like boxes or you know, those little Lindt balls. |
| Eat proportional to what’s in the house | Carys: I do find, especially with children, the more we have, the more we eat. So, I don't think the deals, well, particularly on food that we'll consume very quickly, like crisps in packets or biscuits, things that are high energy that children will eat a lot of or will just eat mindlessly and not sort of part of a meal. I think the more we buy them there, I find we just consume it more quickly. |

#### Theme four: Restrictions as a drop in the ocean of food retail problems

##### Part 1: Not everyone interviewed has noticed the policy coming into force.

| Code | Example quote |
| --- | --- |
| Restrictions are inadequate alone | Arran: It’s not like it can impact a lot but it is something, it’s better than nothing. So I think it’s a good step toward, yeah. |
| Restrictions are not addressing full scope of problem | James: I’m disappointed that it’s such a narrow policy. |
| Restrictions are confusing | James: Yeah, so I was aware of it. I saw it kind of like come in, you know, as it was all happening. But at the time I didn’t like, deep dive into what all of it was and all of it meant. With the way that I kind of read it at the time, it was like, can’t do offers at all. But then I’m wondering if… It then confused me, because there were still some types of offers on that type of food, and I was like, oh, maybe it’s just certain types. Like, is it? I’m guessing it must be specifically adding a free amount or something like that. Because you go to places and they still do like, okay, it’s three packs of crisps for a fiver, for example. So I thought, well, that’s not gone away, you know. [laughs] |
| Restrictions support – Prefers to use price reductions | Arran: I think the people who are in tight budget or something like this, they want to buy like buy one get one free, used to be a good offer for them but now they cannot have it so it might impact them. But on the other hand, the Tesco, sometimes they introduce like something 50% off or 40% off on something so I think the people can buy like that as well. If it’s 50% off or 30%, they can buy two of them. So it’s kind of same thing but different approach. |

##### Part 2: While many expressed support for the restrictions, almost all participants made the point that barriers to healthy eating in the context of the retail food environment were much greater that trouble caused by VPPs. For example, the high cost of fresh produce. Furthermore, most people saw the restrictions as trivial compared to other forms of price promotions, and particularly supermarket loyalty cards.

| Code | Example quote |
| --- | --- |

| | |
| --- | --- |
| Restrictions support – Prefers to use price reductions | Michael: I think they did a good decision. But I’m not sure about the impact, because grocery can instead of buy one get one free, instead of that, they can offer me a discount. So that is the first thing on my mind. So their intention is good and makes sense, and I think it’s somehow, it’s helps. It’s works, but at the end, as long as they can discount something… |
| Policy suggestion – Limit availability of junk food | Mariam: Um, I definitely think there should be a limit on the amount of obviously junk food that’s available, especially if you go to… I find this more in discount stores, though, compared to obviously convenience stores and superstores. But they will have aisles and aisles of drinks and crisps, and just chocolates and cake bars. And it seems more like a free for all, it’s like, a lot of kids, they eat like a kid in sort of a candy shop or something like that. Because it just seems like they have a lot more availability compared to certain superstores. |
| Policy suggestion – Narrow scope to just sweets | Carys: If it's really targeted, I'd probably be inclined to say, I think just do it on sweets. They're terrible. There's completely unnecessary purchase. [some foods] may be like, you know, that's energy and children like them and they're not all bad, but sweets, there's no nutrition, it's just energy. |
| Policy suggestion – Nutrition labelling | Jim: So, nudging people in the right direction, to me, is a great thing, and packaging on food is important to me. I like to look, pick something up and look at the reds and the oranges, you know, if I’m buying something that I’m not quite sure of, maybe crackers, things like that, sometimes I’m thinking that they’re healthy and maybe they’re not. So, I like food packaging labels, I’d like, you know, healthy foods to be cheaper because I realise it’s easy to go and fill up a basket with lots of things, and when you’re busy and you’re a parent and you’re cooking at teatime, sometimes it’s just easier not to cook and they want a microwave. |
| Policy suggestion – Education | Noah: If the government rolled out more education on nutrition, I know they do it already. But you know, to change the mentality and the view to eating fresher food, like, instead of people who just rock up to the… Because I see it there, they just go for the fish supper around the corner. So you know, it starts in school, so I think… It’s like bringing in the smoking ban, you know. |
| Policy suggestion – Extend to convenience stores | Harriet: Mm. I guess it’s still in the like, early stages kind of. But I think yeah, I think if it included supermarket… Sorry, it does. [laughs] I mean like, convenience shops as well as, I think that would make a huge impact. I think a lot of people impulsively shop in like, convenience shops as well. I’m sorry, I know that’s not what this is about, but… [laughs] |

| | |
| --- | --- |
| Policy suggestion – Incentivise healthy food purchasing | Deanna: maybe also an incentive to consumers maybe to eat more healthy, maybe vouchers on certain foods or maybe certain foods be subsidised.<br><br>Kelly: in my opinion, if it was a different way of doing it, where they would say… There was a way that they had to make healthier alternatives cheaper, then I would absolutely vote for that. But doing it in the other direction, I feel like it’s just making things more expensive for everyone, rather than encouraging people to get better options. |
| Policy suggestion – PPs for fruit and veg | Helen: I feel like these kind of policies just put pressure on households that are already struggling. I think if the intention is to make people eat more healthy and not rely so much on, you know, ultra-processed foods then fruit and vegetables should be cheaper, maybe subsidised, I don’t know. I feel like, to be honest when I first moved to England 15 years ago one thing that sort of made me really surprised at the time was how much cheaper it was to buy snacks than it was to buy fresh fruits and vegetables. I think that nowadays maybe not so much because everything’s just so expensive. But obviously if fruit and vegetables are more affordable you would just, I would buy more of it [laughs]. So yeah I don’t think these kind of policies help.<br><br>Dom: I sort of only entertain those bargains on luxury things, because otherwise I'm an ingredients person and there's never BOGOF broccoli! NE: [laughs] Yeah. Dom: Which I do think would be a nice idea if they reintroduced the BOGOFs to put like chocolate and an apple together on the same shelf to disentangle what is a snack versus what is a treat. |
| Policy suggestion – Reformulation | Dom: I think what they need to do is regulate ingredients more, perhaps, and improve the food standards industry a lot more, possibly. In terms of the fact that if you're eating, you're eating like, when I said to you about taste over value, so people are eating good quality food. I think that's what they need to be concentrating on more. That's the other thing I would say to Keir Starmer. There you go! [laughs] |
| Policy suggestion – Supporting cooking at home | Jonny: So I suppose making somehow, yeah, I guess it’s just a case of education and like empowering people to know that they can do that and why it’s really good for them long term health wise to do those kinds of things but, yeah, I mean in terms of legislation. |
| Policy suggestion – Tackle JustEat | Robert: with my mental health, I’ve sort of lost touch with everything, you know? You sort of detach from things a little bit, but it seems a bit like they’ve just took a big swing at it and because obviously, obesity, I can talk myself as someone who is obese, you know, it’s a massive, massive problem. And I’m assuming that’s one of the issues that they’re trying to tackle. Well, that’s the main issue, obviously. They’re trying to deal. But then you’ve got that, but then |

| | |
| --- | --- |
| | you’ve got, like, every other shop like McDonald’s and KFC, so I don’t really see how they can do that and then have a KFC and a Subway every other shop. I don’t… It’s one angle, but I don’t really see how… I don’t know, in conjunction with that, I don’t see what else they’re going to do to tackle, for example, Just Eat and Deliveroo and all the other things. |
| Shopping by scanning for colour discount labels | Jonny: I imagine if you’re in Sainsbury’s and you see the orange price tag which is when it’s like on offer, if that, and my eye often just searches those orange price tags anyway, or when it’s like with the Nectar price advantage or something. So if those aren’t there, and I’m used to scanning for them, then I can imagine that affecting my purchasing habits. |
| Nectar card | Amir: Yeah, I mean just because I’m quite lazy these days so that’s why I opt for online shopping. If like I have some energy I will, see I will go out because I don’t want to stuck in the room all the day. So sometime, not sometime, I’ll say I do that last month I guess, that one particular week I just feel bored and I just go to Sainsbury and do my online shopping over there and also it got Nectar price, so Nectar price, if you buy something in-store so that’s why I kind of like, okay, this thing much more cheaper than yeah.<br><br>9: It used to be advertised like, get a Nectar card, blah, blah, blah, but now it’s really advertised. They’re really hammering home on the messaging with that. That’s the only thing I’ve noticed from Sainsbury’s. |
| Tesco Clubcard | Mariam: Um, I don’t think so. Because anything Tesco is… Well, I don’t shop at Sainsbury’s. I think the last time was a couple of years ago when I was younger. But with Tesco in particular, I feel like because they have their loyalty programme as well, and the Clubcard points, it makes more sense for them to do something like that. They’re already reducing prices, if that makes sense, in a way. So like, getting rid of it a couple of years ago, well, more than a couple of years ago, it makes sense in a way.<br><br>Arran: Yeah, I do use, and I mostly go for the things which are on Clubcard like on offer, but I don’t want too many snacks. I prefer nuts, something like nutritional. So I think… so I use Tesco card but I prefer, majority of the time, I prefer the Tesco Clubcard things because it can save the money as well but if it’s not, then that’s fine for me.<br><br>Jonny: I’m thinking of other special offers or ways that they price things. I can’t remember what the big change was but I remember there was like a big shift where Tesco introduced loads of, I think it’s like yellow ticketed items which are only available, the price is only available to you if you have a club card and… I think I probably heard this on something. It was probably on something like the Food Programme on Radio 4, something like that, where they talk about these |

| | |
| --- | --- |
| | sorts of things which I find really interesting and similarly Sainsbury’s did… I think both supermarkets basically removed a lot of their usual, the ways they had been pricing or doing promotional prices and may… I think it made it more tied, maybe with Sainsbury’s it’s also more tied to Nectar card offers. |

**Part 3: Accompanying these thoughts was a strong sense of scepticism towards food industry actors shared by some**

| Code | Example quote |
| --- | --- |
| Anti-corporate sentiment | Steph: So, I feel like that’s… They always do these, I call them manipulative, things. They just manipulate how they want us to consume. They don’t give us the choice anymore. I have the same thing with all the sugar-free nonsense. We don’t have any choice anymore. NE: Yeah. Steph: So, I kind of feel like they’ve taken away our free will, but I kind of feel like I still see… Like, I do see multi-packs and it’ll be slightly cheaper for buying more, but yeah. |
| BOGOFs not a real deal | Hannah: I don’t know, I kind of feel like BOGOF offers were never really real anyway. Like the product is kind of overpriced in the first place and that’s why that product’s on offer. There’s usually another brand that it’s cheaper to buy two or three of a different brand than it would be to buy the one that is on offer anyway. I think it would only affect you if you then also had to stick to the kind of brand, which is unlikely if you’re also the kind of person that’s really carefully watching your budget.<br><br>Carys: I do like a really good deal, and I have to sort of stop and think, am I getting sucked in or is it actually a good deal? Especially on things I normally buy or if I want to try something. But also, if the ingredients are good quality and it's something as a family we know we like, I'd be thinking about those things. |
| Voluntary restrictions - Skeptical | Luke: I feel like it’s not… Like, they’re just doing it tokenistically. Like, instead of prolonging the inevitable, they’ve just got it done. However, like, Tesco, I don’t go frequently. But what I notice when I do go… Because like, not too local to me. But what I notice is, instead of them being like, “Buy one, get one”, yet again it’s, oh, yeah. Normal price, something extortionate. Clubcard price, and it’s just like as if it’s on sale in the first place. Then Sainsbury’s, like yet again, not too surprised but Sainsbury’s, they frequently have a reduced section, especially for their bakery. Because I know the one I’ve got’s got a bakery there. So like at the end of the day, they will have all their unhealthy items practically just put there on yellow stickers. Because yellow stickers are all the rage. And like, what I’d say is if the government try to ban yellow stickers from there, there’d just be summat else be done about it<br><br>Chloe: I’m gonna say that’s an absolute lie. I just think that’s a lie because when you, I know the rate of inflation’s also impacted by that Tesco’s pricing approach. I remember reading something like that and it just makes you think like are |

| | |
| --- | --- |
| | they doing that, like there’s an ulterior motive if I just say that. I do think that there’s a profit thing like in mind because obviously like a two for one, like they’re missing out on making more money I guess. Obviously that’s the biggest thing they want to do. And obviously them saying that is just, it’s just a front or like a cover for that. So I don’t believe that. No company in my opinion wants the best for any of its customers. They just want you to keep on buying. That’s literally how capitalism works. Like I don’t know, I don’t believe that so yeah.<br><br>Lina: I think, I didn’t know that they’d done that, didn’t know about the policy, so I think it’s bollocks. I think… No, I don’t think it does make any sense in terms of the way how they’re promoting it. So they say it’s because they want to improve our health, which I think the only reason, they’re just trying to reduce their costs in a way. |

**Theme five: The restrictions igniting political and philosophical views**

| Code | Example quote |
| --- | --- |
| Against the restrictions – Blunt tool | Robert: It seems a bit of a blunt tool. I mean, you have to do something, but it feels a little bit like a sugar tax. It feels a bit ham-fisted. I don’t know. I must admit, I’m not really up to date with a lot of the government policy at the moment. I used to be really on top of government policy and that kind of thing and, like, I’ve been to a Question Time audience and that kind of thing. |
| Against the restrictions – Paternalism | Judith: I’m not sure it’s the government’s place to be dictating what people eat, really. I think it’s a good idea that they put information out there because there will be some people that take it on board and think, oh, maybe I should improve my diet and everything else, but I do think there are die hard people who just take no notice, they eat what they want to eat regardless.<br><br>Lina: So I think for me, I still don’t think it’s a good idea. And why is that? Because I’m not taking into consideration just myself, I sort of try and look back into when I needed it and I know there are a lot of families which could need it, so it’s very selfish to think I don’t need it and I’m trying to eat healthy so everyone should be eating in the same way. It’s just like me being vegetarian, I feel like people who say, “Oh, I’m vegetarian so you have to be this way, you can’t eat meat,” like it’s very selfish, everyone is different. And no, I don’t like it. It doesn’t effect my life but I don’t like it.<br><br>Steph: I just feel cost of everything is going up. Bills, clothing, everything is going up. One thing that you kind of hope that you would have some ability to control is the price of food, but I just feel like these companies are just taking us and ripping us off half the time. NE: Yeah. Steph: But yeah, I do genuinely feel that food is one thing that it shouldn’t mess with the prices of. |
| Mistrust of government | Hannah: I think the government kind of intervention, as long as it’s kind of hand-in-hand with education is a good thing. But it also has to be kind of correct and away from like lobbying for example [laughs]. What comes to mind is the kind of concept of, and this is very old now, but the kind of concept of like the promotion of dairy products being the only form of calcium. I say that as someone who drinks dairy products and hasn’t got an issue with them health wise. But there’s the sense, I will always have a slight sense of not entirely trusting government interventions if I’m completely honest. Unless you can really peel back the layers as to like, where they’re coming from. |
| Paternalism critique doesn’t | Ruth: I think it’s good. I think we’ve got like, a lot of processed things on shelves, and I think to like protect kids and stuff. I think it’s a good policy, fair enough. But like, I think one again, we should be able to make autonomous decisions, you know. So it’s like, it’s kind of like we’re getting our decision taken from us, you know. |

| | |
| --- | --- |
| apply for this specific context | Carys: Yeah, it's something I'd be worried about because I think by and large, I think most people, us included, we really are watching the pennies and shopping is a huge part of our budget and it is getting more and more expensive. It's quite alarming how expensive everything is. So, in some ways I feel like it's a bit patronizing or paternalistic to have someone dictate how things are sold and the cost and so on, if there is a way to buy things more cheaply. But if it's just limited to very high fat, high sugar products, I would probably be supporting that, because there are hopefully other alternatives or there's still a way to buy it cheaply.<br><br>Noah: I guess, on a personal level I’m against the nanny state aspect of it. I can see it… Actually, I’m aware of where it’s still, it’s still on the cold meats fancy sections of like, salami, chorizo. But I can see the merits of it, I guess,…Because I guess an example, with the partner being a primary school teacher in… I’m actually in what would be classed as the low-income area of [north western city]. She’s in a worse lower, low… You know, income area. And to know that she teaches 6-year-olds who don’t really have teeth because of the sugar intake. So I can see the merits of it, of course. |
